# Implementation of a randomised controlled trial to test an integrated care pathway for infants at risk of poor growth and development: a realist-informed process evaluation

**DOI:** 10.64898/2026.12.29.26371213

**Authors:** Marie McGrath, Shimelis Girma, Melkamu Berhane, Mubarek Abera, Endashaw Hailu, Hatty Bathorp, Carlos Grijalva-Eternod, Emma Beaumont, Mirkuzie Woldie, Alemseged Abdissa, Tsinuel Girma, Marko Kerac, Tracey Smythe

## Abstract

Globally, one in five infants is born or becomes vulnerable in the first six months of life, facing elevated risks of mortality, illness, malnutrition, poor growth and development. Outpatient care has been recommended for severely malnourished infants under six months by WHO since 2013; expanded scope now includes those at risk of poor growth and development. However, most national policies still recommend inpatient care due to questions about the effectiveness and feasibility of case management in outpatient health services.

To address these evidence gaps, the first randomised controlled trial (RCT) of the MAMI Care Pathway was conducted in outpatient clinics in Ethiopia. The MAMI Care Pathway is an integrated nutrition-health approach to managing at-risk infants under six months and aligns with WHO guidance. This embedded realist-informed process evaluation explored the intervention’s functioning during RCT implementation and its broader applicability for scalable sustainable care.

We conducted purposive and convenience sampling to interview 40 participants (mothers, fathers, health workers, study nurses) from intervention and control arms (Jan 2023 - Jan 2024). Secondary qualitative data included team meetings and records. Data analysis involved inductive and deductive analyses and national consultations.

The RCT found strong positive effects on breastfeeding rates. The evaluation identified synergies between improved breastfeeding counselling, maternal mental health support, regular contact and interpersonal cooperation. This may explain these effects, as well as significant developmental outcomes, both reported elsewhere. We identified how the intervention empowered mothers and health workers to act together. Mothers, fathers and health workers reported improved infant and maternal wellbeing, including child development and maternal self-care.

The evaluation helped explain the limited effects of the RCT on infant growth, maternal mental health and quality of life. Differences within and between settings influenced implementation modalities, consistency and strength, which varied over time. The burden of RCT data collection competed with intervention delivery. The intervention attracted more complex cases through case referral, and for some, the support available appeared insufficient to meet their needs. Difficult socioeconomic circumstances influenced intervention effects in unexpected ways, introducing variability.

Clinic and study staff were motivated by inclusive team leadership, on-the-job peer mentorship and a shared trial vision. Embedded staff generated valuable knowledge that was applied during implementation. Demand for the intervention among staff and mothers persisted post-trial, though sustaining improved quality of care would require wider system support. Control clinic data revealed hidden negative consequences of gaps in existing outpatient services.

This study provides evidence that expanded outpatient care for at-risk infants and their mothers within routine services is feasible, acceptable, valued and impactful. Although implementation perfection was not reached, it was not a prerequisite for impact. The approach has strong integration potential. Failure to pursue expanded, proactive service delivery risks adverse consequences for infants, families and health workers.

Our findings inform national uptake of 2023 WHO malnutrition guidelines and allied maternal and child health policies. A realistic, responsive RCT provided transferable learning towards securing integrated, equitable systems for scalable, sustainable person-centred care. It revealed important directions for localised, dynamic implementation research within health systems.

## Introduction

Globally, one in five infants under six months old (u6m) is born or becomes vulnerable and is at increased risk of death, illness, malnutrition, and poor development (at-risk) [1, 2]. Inaccessible inpatient care prompted the World Health Organization (WHO) to recommend outpatient case management for severely malnourished infants in 2013. However, most national malnutrition guidelines retained inpatient treatment, due to a lack of evidence on the effectiveness of outpatient care in low- and middle-income countries [3–6] and uncertainty regarding the feasibility of integration into health systems [7]. The WHO malnutrition guidelines update in 2023 further expanded the scope to infants u6m at risk of poor growth and development [8], with even greater implications for health systems. National policy updates of malnutrition guidelines and international efforts to support country processes are underway [9].

The management of small and nutritionally at-risk infants under six months and their mothers (MAMI) Care Pathway (MAMI-CP) was collaboratively developed in 2015 [10] as a global resource to help implement WHO 2013 recommendations for u6m outpatient care. It follows integrated care pathway principles and was designed to align with the Integrated Management of Childhood Illness (IMCI) [10, 11] and support WHO guideline implementation. It has been implemented in multiple settings [12], including refugee contexts in Ethiopia [13]. It aligns with the WHO 2023 malnutrition guideline update [14] and is directly applied and referenced in corresponding WHO/UNICEF implementation guidance [15].

To help fill priority research gaps [16], a five-year UK–Ethiopia research partnership between London School of Hygiene and Tropical Medicine (LSHTM), Jimma University, GOAL Ethiopia and Emergency Nutrition Network (ENN) investigated how the MAMI-CP worked and to what effect in outpatient health facilities in Ethiopia. The MAMI RISE Project comprised formative research, a RCT, process evaluation and economic evaluation. Pre-trial formative research reiterated the need for implementation evidence to inform national policy decision-making [17]. These findings informed an embedded process evaluation - this paper - conducted during trial implementation.

The guiding theory underlying the MAMI-CP is that nutrition, health and social components act synergistically offering the greatest potential for improving infant and maternal outcomes. The mechanisms through which these effects are generated refer to the reasoning and responses of individual or collective actors as they engage with resources introduced by the intervention within a given context [18]. Such mechanisms are likely to involve biological, behavioural and social processes that are often hidden, interact with one another and are influenced by dynamic, multi-level contexts and personal circumstances [19]. To complement quantitative results from the RCT and grow wider MAMI-CP evidence, we embedded a realist-informed process evaluation to investigate if the MAMI-CP worked, for whom and how during the trial [20, 21]. Our objectives were to better understand and interpret RCT outcomes, update programme theories, and appraise integration potential for health systems. The RCT was completed in January 2024; the results for main outcomes at six months are reported elsewhere. In brief, 20.2% (n=2179) of screened infants were enrolled to participate in the trial. The RCT found strong, significant positive effects on breastfeeding at six months (exclusive breastfeeding and predominant breastfeeding rates). There were limited effects on infant growth ((mid-upper arm circumference (MUAC), weight-for-age (WAZ)), maternal mental health and quality of life. More infants screened at intervention clinics had IMCI danger signs and were excluded from the trial (but referred for medical treatment). Infants and mothers in the intervention arm were also more vulnerable at enrolment (infants: smaller, younger, feeding difficulties, problematic crying and sleep, poor growth, twins; mothers: more mental health problems, adolescents). Morbidity and mortality outcomes were similar in intervention and control clinics. However, in the intervention arm, deaths happened sooner (unrelated to the intervention), and there were more inpatient visits. There was no association between household socio-economic status and infant outcomes. A secondary analysis of infant developmental performance, also reported elsewhere, found a significant positive effect on infants’ developmental scores at six, 12, 18, and 24 months of age after adjusting for key infant and maternal factors.

The maternal and infant outcomes at six months and the effect of the MAMI-CP on infant developmental performance from six to 24 months of age from the RCT are reported elsewhere. For this paper, we report findings that help interpret the RCT outcomes and their implications for national and international policymakers.

## Methods

The RCT was approved by the LSHTM Research Ethics Committee (26527), the National Research Ethics Review Committee (03/246/293/22; 17/247/600/23) and the Jimma University Institute of Health Institutional Review Board (THRPG/481/21). The RCT was registered with ISRCTN (https://doi.org/10.1186/ISRCTN47300347). The approved RCT protocol included the objectives and outline methodology of the process evaluation. The process evaluation study received further ethical approval from the Jimma University Institutional Review Board (JUIH/IRB/285/23) and the LSHTM Research Ethics Committee (28206). There were no deviations from the approved process evaluation protocol.

Iterative refinement of data collection and analysis was consistent with the realist-informed study design. Similarly, data diversity rather than data saturation was sought. Permissions from local authorities were also secured by the local researchers ahead of data collection in both locations. The study was conducted in accordance with the Trust Code – A Global Code of Conduct for Equitable Research Partnerships to ensure fairness, respect, care and honesty [22]. Researcher positionality, reflexivity and equitable research partnership is included in S14 Box C. Additional information regarding the ethical, cultural, and scientific considerations specific to inclusivity in global research is included in the Supporting Information (S7 Checklist). MM was the lead researcher (female, BSc, PhD candidate (LSHTM), paediatric dietitian, public health nutritionist (international), UK), and SG was the field researcher (male, BSc, MSc, PhD Candidate (Jimma University), researcher, experienced mental health specialist nurse, Ethiopia). Further details are included in S1 Table A. Except for TS and MW, all authors were also co-researchers for the RCT.

We adopted qualitative and realist research reporting guidelines and techniques for this study (S1 Table A) [23, 24]. We considered a broad range of effects, from those measured as RCT outcomes to wider impacts on people, structures and systems, including those resulting from social interactions. Initial Programme Theories were developed by the lead researcher (MM) in collaboration with MK and TS and drew on a pre-trial feasibility study [17], team expertise, and experience at local and international levels (S5 Fig A). An overall Programme Theory described the anticipated mechanisms through which the intervention was expected to generate its intended outcomes (Fig 1a) in the context of the RCT (Fig 1b). We identified mother-centred mechanisms of action that we expected would most directly contribute to RCT outcomes (S2 Table B). Optimistic and pessimistic Programme Theories from the perspectives of mothers and health workers were developed to mitigate researcher theory-induced blindness, strengthen contextual relevance, guide interviews and analysis, and emphasise person-centred care (S6 Content A).

**Fig 1a:**
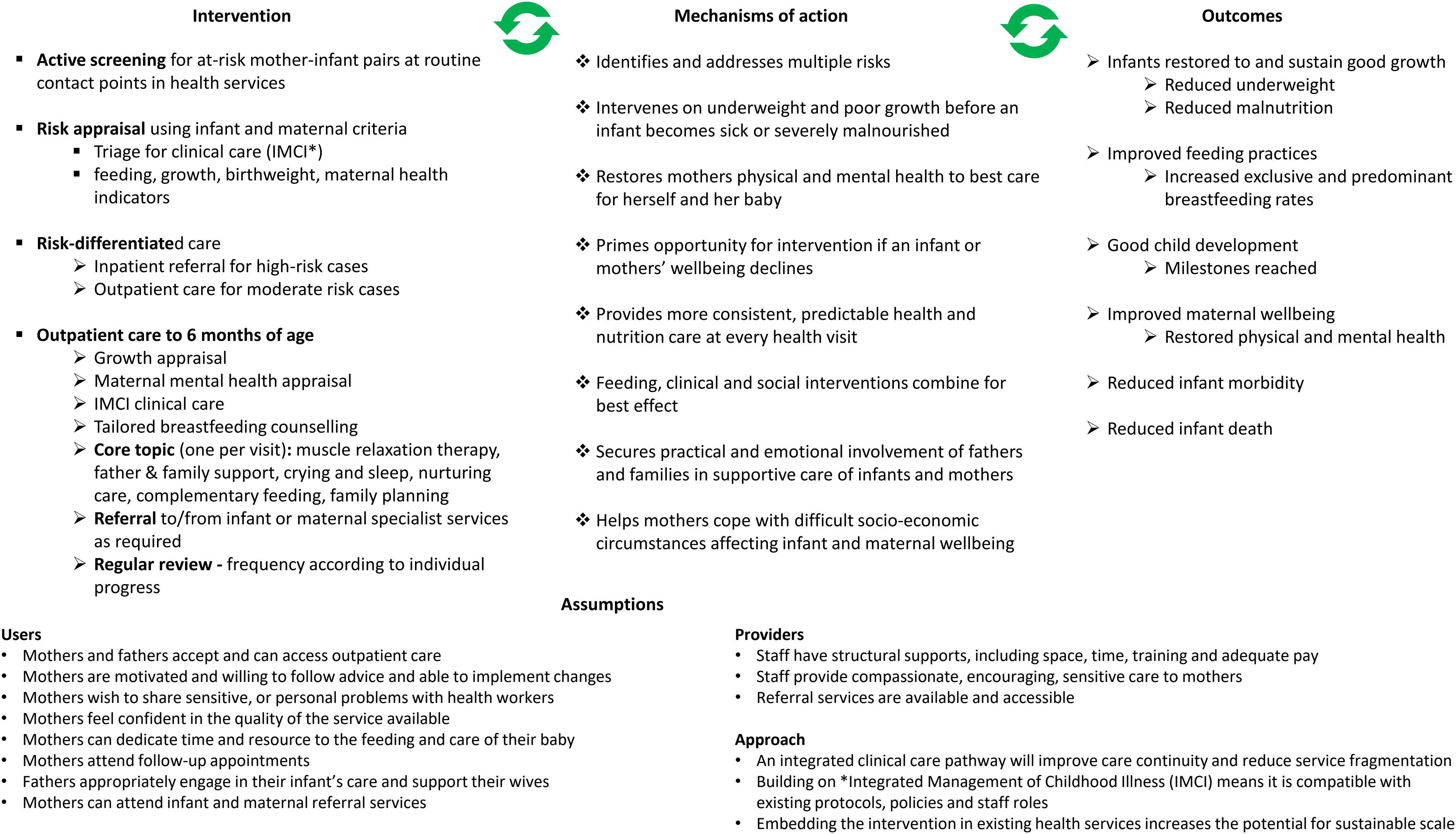
Programme theory for the MAMI Care Pathway intervention.

**Fig 1b:**
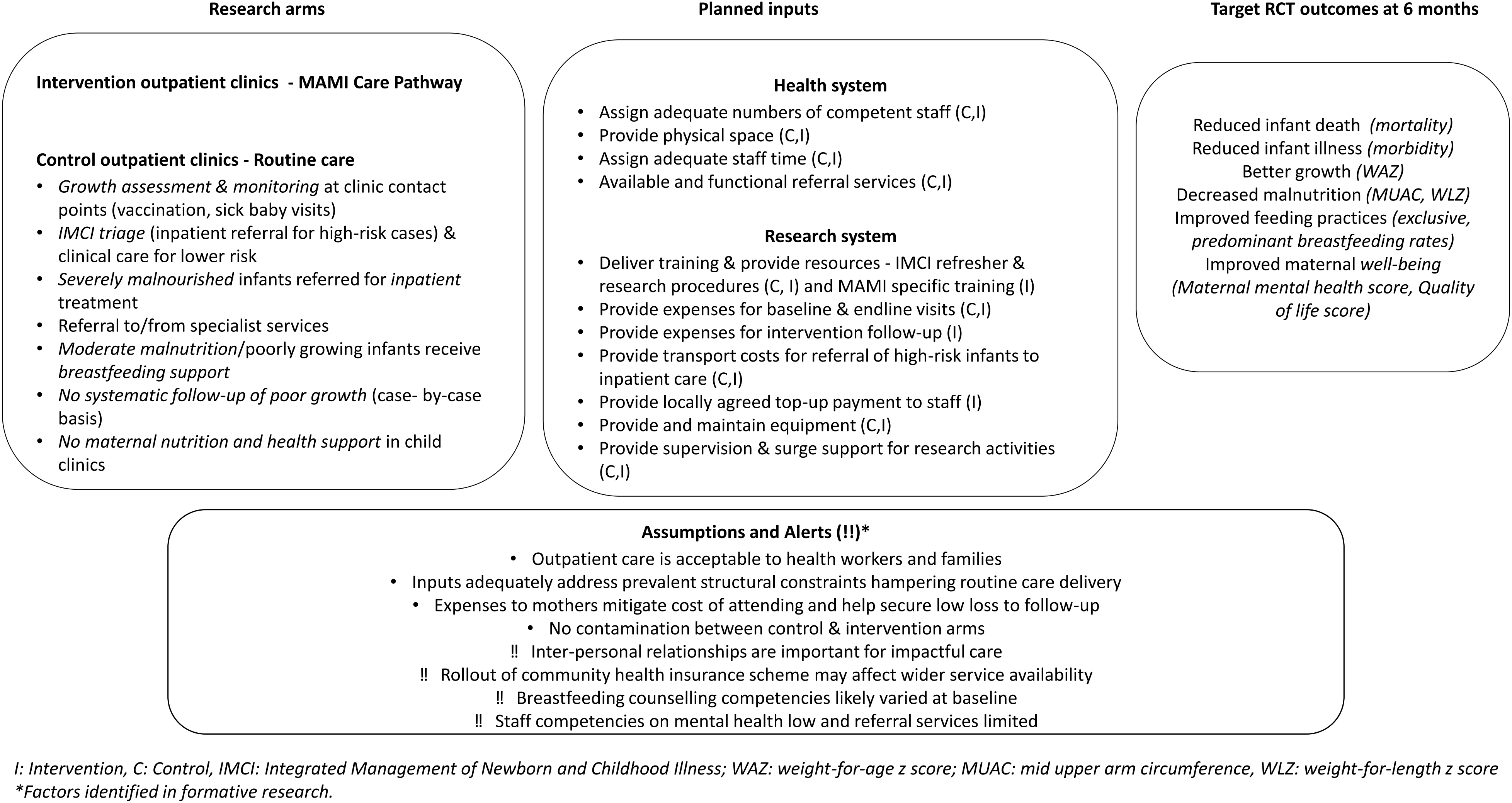
Implementation of the MAMI Care Pathway intervention in the context of the RCT.

The evaluation used qualitative data collected throughout the RCT implementation. Primary data comprised 40 interviews with mothers, fathers, health workers (clinic nurses, health extension workers (HEWs)) and study nurses in intervention and control arms (Fig 2). Secondary data comprised a) implementation experiences documented in weekly RCT team meetings, incident logs and a risk register, b) observations and discussions during country visits by the lead evaluation researcher (MM, Jan 2023, Jan 2024), c) written notes from four in-person RCT team meetings, and d) reported experiences of the field researcher (SG) during trial implementation.

**Fig 2:**
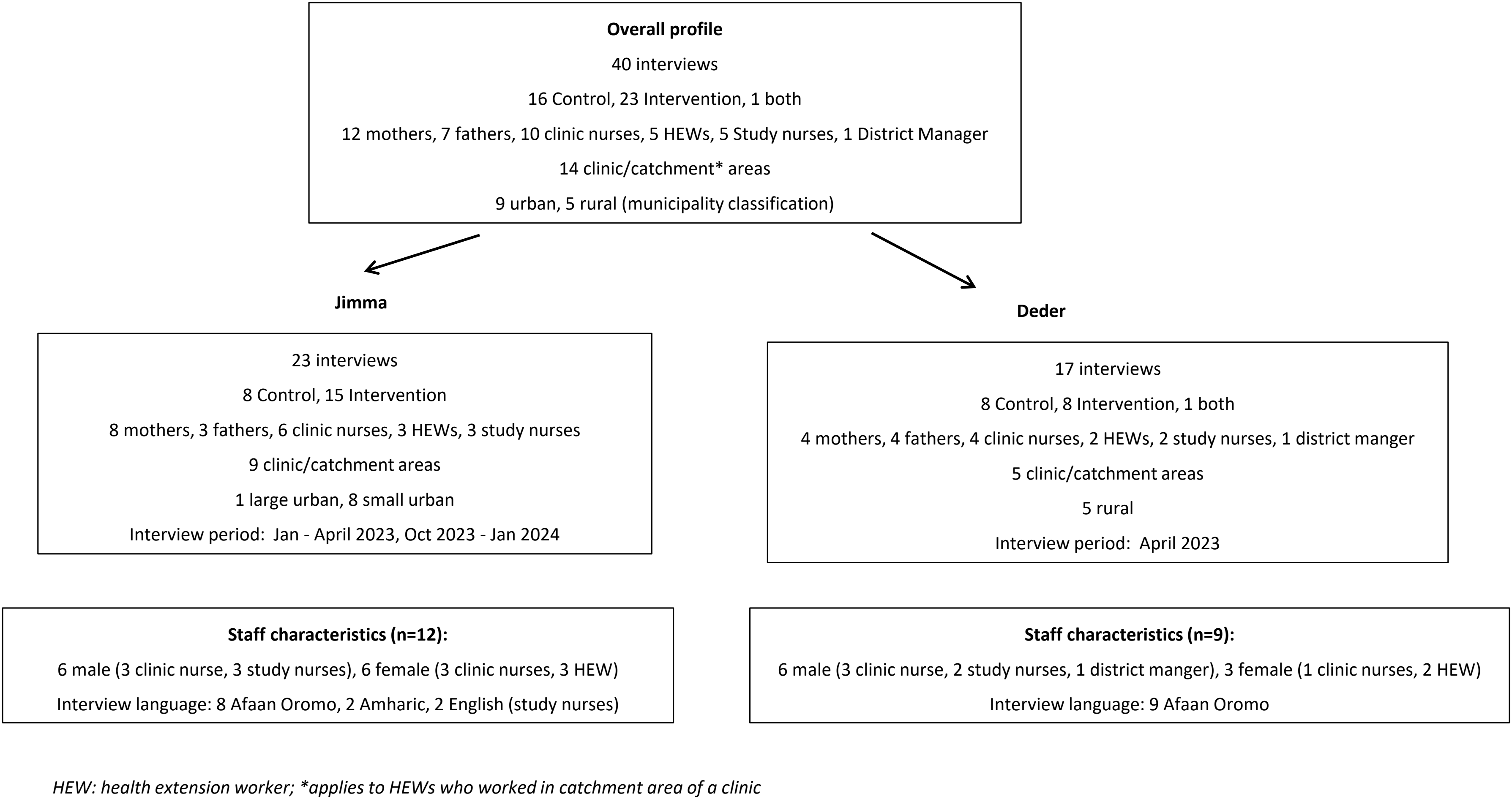
Profile of interviewees (overall and by setting)

The details of the RCT methodology and intervention are published elsewhere. Trial enrolment took place from August 2022 to August 2023. Intervention and follow-up to age six months were completed in January 2024. Six-month endline data was available for most mother-infant pairs who participated in the trial (85.4%, n=1863).

Interviews for the evaluation were conducted between 26th January 2023 and 15^th^ January 2024 in three phases (Phase 1: Jimma, Jan to April 2023; Phase 2: Deder, May 2023; Phase 3: Jimma, Nov 2023 to Jan 2024). Mothers and fathers were interviewed once their infant had completed the 6-month endline RCT assessment. Study nurses and health workers were interviewed throughout trial implementation, including in clinics where the intervention had recently finished (Phase 3).

In-person interviews were conducted by a field researcher (SG, male) in English, Amharic, or Afaan Oromo (n=38) and by the lead researcher (MM, female) in English (n=2) at health centres or Jimma University (study nurses only). We used purposive sampling to capture diverse experiences and participant characteristics, and convenience sampling for feasibility reasons. Clinic nurses, study nurses, and the field researcher identified interviewees. Informed and written consent was secured and witnessed by the field researcher before each interview. Following open questions, we invited interviewees to cross-examine our mother-centred programme theories. Interviews were recorded on an audio recorder and directly transcribed by SG into English.

Data analysis began as soon as data collection started. We used NVivo v14 (released 2023) to manage interview data. Data analysis and coding were led by MM and reviewed with SG and TS. MM initially read transcripts to understand the data content and quality. MM and SG discussed every interview to clarify, reflect, and update questions and the person profile of subsequent interviews. MM then examined transcripts for emerging issues (inductive) and explored data for evidence to confirm, challenge, or extend initial programme theories (deductive). We generated evidence-informed (substantiated by data) and inspired (stimulated by data, “may have”) theories. Emerging issues and reasonings were noted in word documents and discussed with RCT co-researchers during weekly meetings. Synthesised findings were discussed with co-researchers remotely (July 2023) and in-person (Sept 2023), after Phases 1 and 2 were complete.

Initial analysis was conducted blind to RCT six-month outcomes and development outcome secondary analysis. Further data exploration was made considering trial six-month findings. Early full analysis was discussed with RCT findings during national in-person consultations (July 2024, January 2025) that informed final analysis and priorities for this paper. The January 2025 consultation coincided with Ethiopian processes to update national malnutrition guidelines; we informed these conversations and learned from them, brokered by our national co-researchers and advisors [25].

We evaluated individuals’ experiences and implementation realities to identify reasons that may explain RCT findings. We used narrative to synthesize our findings, figures to describe mechanisms and explanatory theories, illustrative quotes and case stories to evidence and personalise data, and supporting information for further details. Interview guides are available on request from the corresponding author.

## Results

### How the MAMI-CP worked for individuals

Across intervention clinics, mothers, fathers, health workers, and study nurses reported “magical” impact on child growth and development, particularly in difficult cases where improvements were least expected, and where mothers expressed lost hope (Cases 1, Cases 2). Positive impact on child development was regularly reported by mothers and fathers as a benchmark of intervention success and family satisfaction and happiness. Parents used older siblings, twin siblings, and friends’ children as benchmarks for progress. Mothers, fathers, and health workers reported improved maternal mental health and well-being. Even when maternal circumstances remained difficult, they reported that mothers coped better, slept better, and felt happier. As a result, mothers invested in better care of themselves and their infants.

Proactive, holistic risk screening, regular growth appraisal, improved (consistent, personalised) breastfeeding counselling, maternal mental health and wellbeing support, and intensified father support had synergistic effects (Table 1). Health workers, mothers, and fathers were convinced by the “surprising” effects of the muscle relaxation technique on maternal wellbeing, breastmilk production, and infant growth that they experienced (S10 Cases A). Regular contact with consistent staff in the intervention arm nurtured closer relationships, enabled more personalised care, and built mutual trust. Direct father involvement was often critical but not always needed or useful, and some fathers reported feeling underappreciated and misunderstood (S9 Box B). Mothers supported each other through informal peer networks and referred at-risk cases they knew, prompted their increased awareness and positive experiences. Some mothers reportedly bypassed health posts, drawn by the “higher quality expanded care” at intervention clinics. After the trial ended, the intervention was missed by some mothers, and both the intervention and the trial process were missed by some staff.

**Table 1:** How the intervention worked, under what conditions and to what effect for individuals enrolled in the MAMI Care Pathway RCT.

| **How the intervention worked or not for whom** | **Implementation conditions (research and health systems)** | **Experienced effects** |
|---|---|---|
| **When it worked**<br>• Approaching **maternal wellbeing through the infant lens** helped mothers to justify time and resource for self-care and for fathers to escalate support<br>• **Visible effects** (increased breastmilk, infant growth & development) evidenced impact **of invisible actions (counselling, breastfeeding, relaxation techniques)** that made it witnessable and ‘real’.<br>• **Evidencing good growth** (not just finding poor growth) **motivated** mothers to attend and sustain practice and refer community cases and health workers to reinforce it to everyone’s personal satisfaction and self-credit.<br>• **Personalised, breastfeeding counselling** support was accepted and practised by mothers as it was respectfully provided, relevant and feasible and she had time to do it<br>• **Maternal mental health assessment & basic support (muscle relaxation technique)** gave mothers insight, helped them cope, reduced their stress, improved their sleep and increased breastmilk production contributing to infant growth and maternal wellbeing.<br>• **Engaging fathers** where mother’s need it and where fathers want to and can, sparked escalated emotional & practical support for mothers that led to better maternal and infant wellbeing and stronger partner relationships.<br>• The approach **refreshed perspectives** and incited **better routine care** (IMCI), by reminding staff of its (and their) importance and making it possible for them to do what they want to do or try to do but often can’t.<br>• **Regular follow up** with **embedded, consistent, compassionate staff** nurtured close relationships and built **critical trust & intimacy** with mothers for sensitive, personalised care<br>• Proactive assessment of **infant crying and sleep** prompted mothers to share and get advice for concerns she had not considered relevant, or she felt was beyond scope of the health workers’ role<br>• Screening identified **high risk mother-infant cases** needing urgent referral.<br>• **Screening identified low birth weight/premature babies** not under community follow-up despite poor growth who responded to intervention<br>**When it didn’t work so well**<br>• **Exclusive breastfeeding not feasible** for mothers (practical conflicting demands) or **not enough** (not growing well despite exclusive feeding)<br>• **Maternal mental health** support **insufficient** to address some individual needs<br>• **Challenging socio-economic situation** of families overwhelmed care capacity and potential impact of services<br>• **Unknown factors** (congenital/illness/maternal health/nutrition/complexity/history) compromising impact<br>• **Historical difficult pregnancy/birth/early postnatal** care contributed to complexities in case management and likely limited degree/speed of effects | **Limiters**<br>• **Training insufficient** to address varied baseline competency gaps for existing (breastfeeding counselling) and new (maternal mental health components, child development) components<br>• **Research data collection burden high** and may have limited early intervention strength<br>• **Implementation strength likely improved with time** (normalised, learning by doing) but not to full potential<br>• **Implementation strength** for core components varied and likely limiting full impact (breastfeeding counselling, maternal mental health)<br>• **Socio-economic conditions beyond reach of clinic care buffering effects of direct care**<br>• S**tudy nurses directly providing intervention** in Jimma may have led to overstretch and less integrated care compared to Deder<br>• **Factors beyond control of research team periodically interrupting care (**conflicted demand on staff time, e.g. health service v research needs<br>• Over-dependence on research team individuals came at at **personal and professional cost**<br>• **Administration and logistical challenges** sometimes hampered timeliness and consistency of activities<br>**Enablers**<br>• A motivating **shared vision and purpose** was possible as the trial was addressing needs and constraints staff experienced in routine services **in ways they had identified** were needed.<br>• **Collegiate and inclusive research team leadership** from Jimma was infectious, creating role models and leading by example for study nurses<br>• **Addressing structural barriers (space, pay, equipment) liberated staff** to do what they feel is needed, want but often can’t to help them deliver quality care<br>• **Expenses** to mothers for research visits (regular follow-up in intervention arm) was considered **unconditional income support** that likely **incentivised attendance and return** especially when babies were growing better (didn’t look sick).<br>• **Providing trial information to parents on why and how care components were relevant to infant wellbeing was appreciated,** broadened understanding, countered suspicions, encouraged care-seeking, recommendation uptake and incited personal action.<br>• **Embedded research and health staff** helped **maximise effects** of what was possible under trial circumstances<br>• **On-the-job mentoring** by study nurses (showing by doing) was non-threatening, appreciated and useful for clinic nurses and likely improved care quality and research data accuracy<br>• **Mothers provided personal resources to the system** (advice, feedback, referral, encouragement) that helped improve uptake, practice, motivate and sustain efforts. | **When it worked *(intervention arm)***<br>• Restored hope for at-risk babies<br>• Improved infant growth & development<br>• Empowered mothers and health workers to do the best in their circumstances<br>• Improved, feasible, sustained breastfeeding practices<br>• Less stressed, more rested, confident, competent mothers<br>• Increased maternal self-care<br>• Happier families<br>• Worked for complex cases<br>• Worked for low birth weight babies<br>• Identified higher risk cases hidden from formal system<br>• Higher expectations, more health care seeking and system accountability<br>**When it didn’t work so well *(intervention arm)***<br>• Inadequately growing and developing babies<br>• Unwell babies<br>• Worried parents<br>**When it was stopped (*intervention arm, post-trial)***<br>• Continued demand from some mothers for better care (growth monitoring)<br>• Continued improved care quality for some linked to professional development (counselling skills, weight measurement)<br>• Sustained improved care likely not possible without structural & professional support<br>• Increased maternal expectations for care (routine care now less acceptable)<br>• Worried staff unable to forget and now address surfaced (and now rehidden) needs<br>• Dissatisfied staff unable to meet witnessed needs<br>**When it was missing *(control arm, reported pre-trial practices both arms)***<br>• No hope for some babies considered lost causes, disengaged mothers, disinvested fathers<br>• No attention to mother’s wellbeing<br>• Inconsistent routine practice, focused on illness management<br>• Babies not sick (satisfied parents) but some not growing, developing babies (worried parents)<br>• Destructive, undignified coping mechanisms in families<br>• Lower family expectations, minimal health care seeking (only if sick)<br>• Dissatisfied health workers (too busy, unsure how to manage cases |

We did not formally measure empowerment, but it was reflected in interview reports and evident in action (Figs 3 and 4) [26]. We identified both visible and invisible mechanisms of action. The intervention enabled mothers and health workers to access personal, social, and formal support that built their confidence and competence to act as needed and wanted, with noticeable positive effects. These positive impacts incentivised clinic return visits, self-care, and paternal support; families reported being happier. Structural and professional support received by clinic nurses empowered them to do what they wanted, but couldn’t, in previous routine care. Job aids and counselling cards added structure and improved the consistency, ease of delivery and practicality of advice offered.

**Fig 3:**
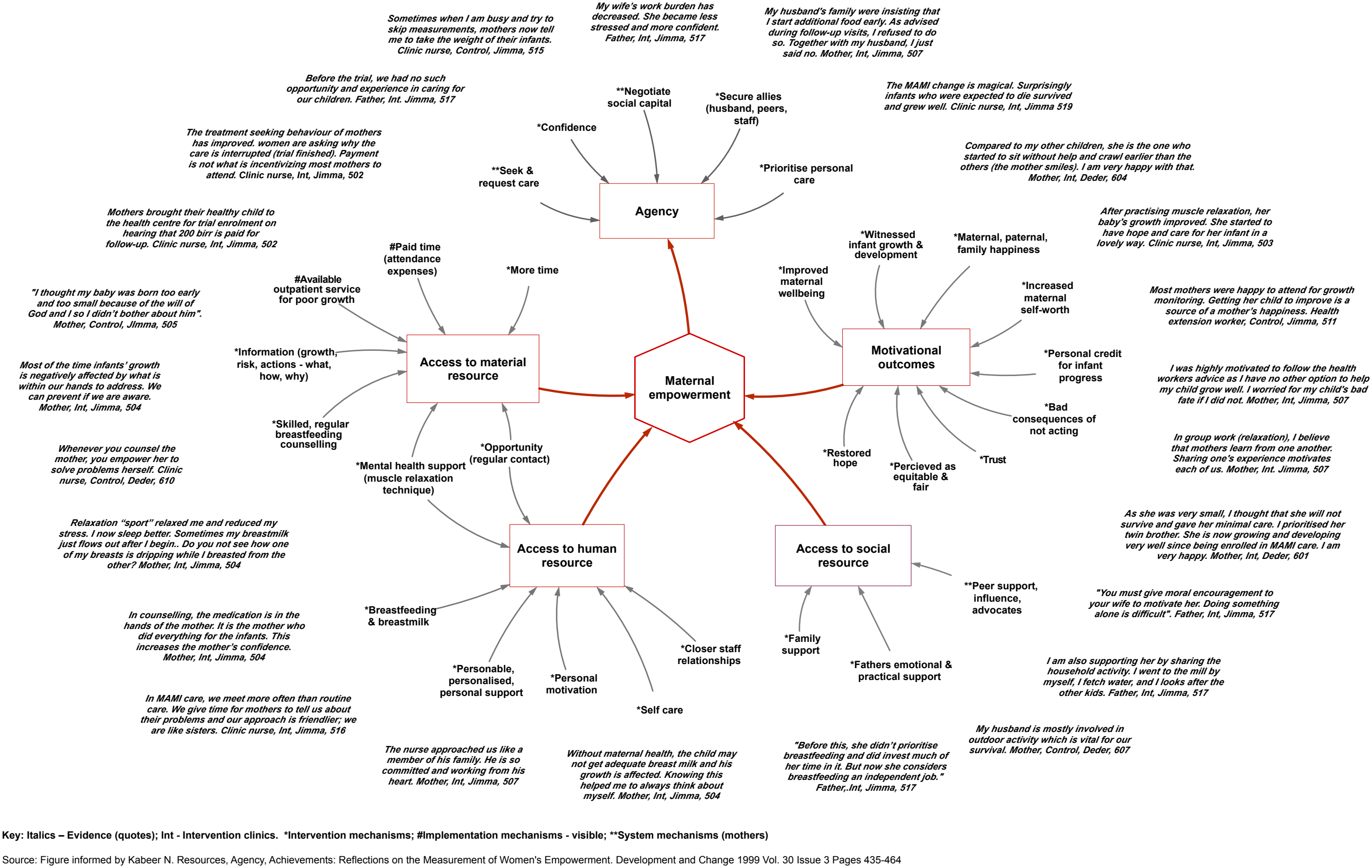
Maternal empowerment in action.

**Fig 4:**
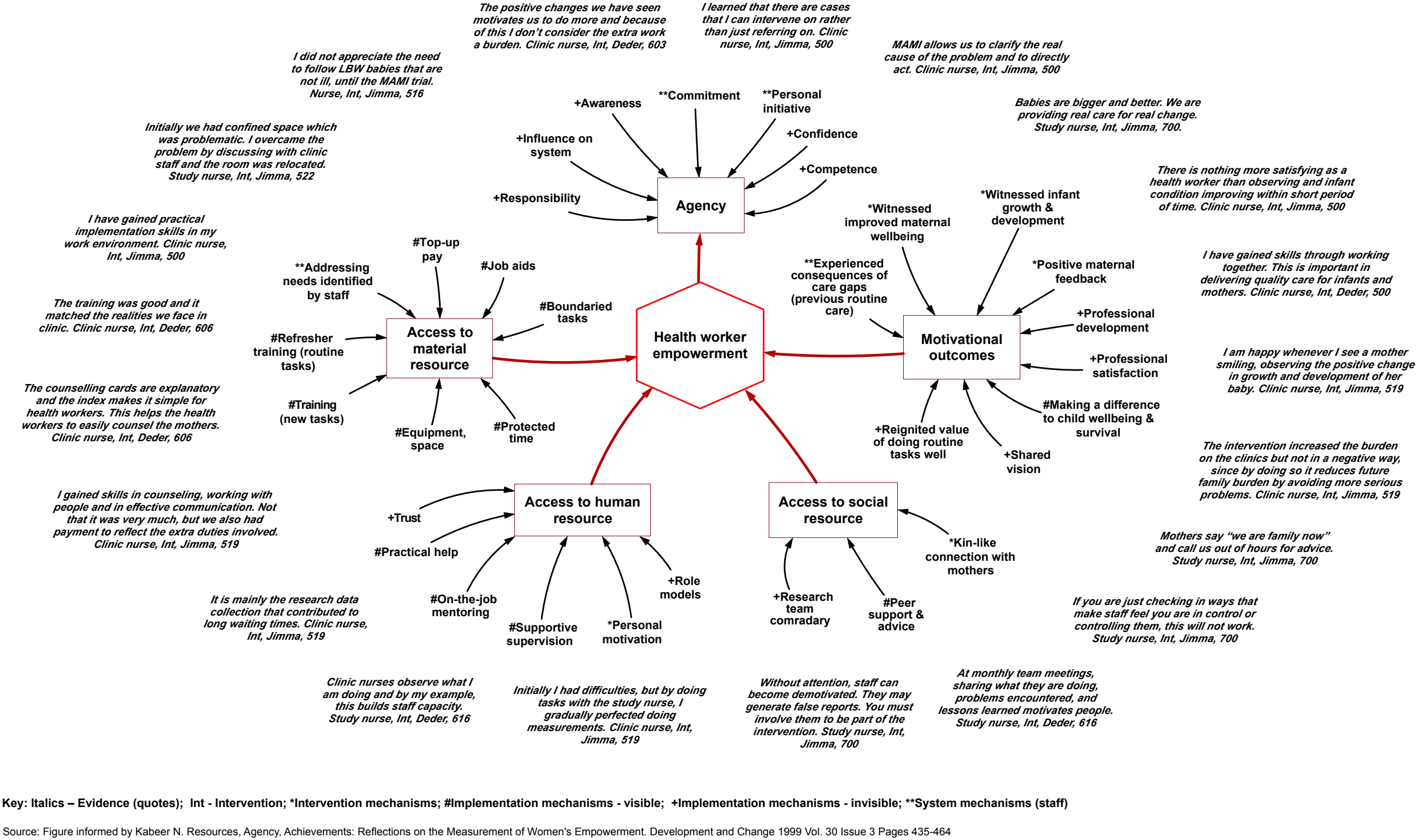
Health worker empowerment in action.

Some health workers reported being frustrated by lack of social assistance limiting intervention effects. They noted that the Productive Safety Net Programme (PSNP) – an established large-scale social protection initiative - was inaccessible to mothers in Deder and unavailable in Jimma. Some provided personal resources to help distressed mothers. However, for some mothers in dire situations, having “no other option” motivated them to follow advice closely, activating an inner strength with good effect (Cases 1). Some health workers in Deder viewed the intervention as fairer than malnutrition treatment in older children, which provides therapeutic food to selected cases only.

For some mothers and infants, the intervention did not work well enough, as reflected in inadequate growth, persistently unwell infants, and worried, stressed parents. Limited success was reported with some twins, infants with congenital problems or disabilities, unwell mothers, histories of problematic pregnancies/births/early life, adolescent mothers, and mothers in very difficult socio-economic circumstances (Cases 2). Some infants did not grow well despite exclusive breastfeeding which puzzled clinic nurses. For other mothers, exclusive breastfeeding was not feasible due to external work demands. Some mothers chose not to practice muscle relaxation; others were uncomfortable discussing their socio-economic circumstances. Overwhelming domestic burdens, economic strain, and the death of a baby contributed to poor maternal (and paternal) mental wellbeing. Some mothers were not adolescents at the time of the trial, but a history of adolescent motherhood fuelled ongoing difficulties (S12 Cases C). Some mothers had poorly growing infants despite relatively better financial security, higher education, or health training. We identified missed early opportunities to identify and support at-risk infants and mothers in routine services, such as low birth weight (LBW) infants and twins with early poor growth (Cases 3). We identified consequences of absent or inconsistent outpatient services (Table 1; S11 Cases B) and possible reasons for shortfalls in care quality (S8 Box A).

### Implementation realities of the trial

Research processes enabled and limited intervention effects in both anticipated and unanticipated ways (Table 1). Health and research systems influenced each other, affecting the intervention’s implementation. Details are elaborated in S3 Table C. Key considerations for interpreting trial outcomes are synthesised below.

Planned structural supports (top-up pay, supplementary and protected staff time, more space, equipment) addressed key barriers to improving routine care quality and accommodating both the MAMI-CP and research components. Expense payments to mothers helped secure high return rates to intervention clinics; for some mothers, these payments also served as a source of income. Parents appreciated trial information explaining the reasons behind the advice. This new understanding incentivised uptake. Practical adaptations, such as arranging space, managing patient flow, and securing privacy, were initiated by staff and helped achieve effective care. Privacy needs varied and were not always possible to accommodate due to limited space and efficiency adaptations (e.g., group work instead of one-to-one sessions). Vaccination days were prime opportunities to identify cases for trial enrolment, but high caseloads and rapid turnover, combined with RCT data requirements, made it less effective to deliver the intervention during these visits. Surge support from study nurses on vaccination days and intervention delivery on alternate days addressed this.

Unexpectedly, implementation modalities for the intervention evolved differently between Deder (provided mainly by clinic nurses) and Jimma (more often provided by study nurses who had clinical experience). Mothers, however, did not distinguish between study and clinic nurses and expressed high satisfaction with both cadres. Staff described renewed personal commitment and action to deliver better quality health and nutrition (IMCI) care across both study arms. In control clinics, nurses reported improved growth assessment, leading to greater identification of at-risk cases, more referrals, and positive effects (improved growth, reduced frequency and severity of illness, and maternal satisfaction). This led to higher but reportedly manageable outpatient caseloads (S8 Box A and S13 Cases D). Some study nurses stepped in to fill gaps in routine care in control clinics, mainly at baseline assessment, on professional and ethical grounds (S8 Box A).

The research data collection burden was high and may have compromised intervention delivery as staff juggled both sets of demands; pre-trial training prioritised research processes without fully considering their implementation alongside the intervention. Initial and top-up training was insufficient to address varied capacity shortfalls for existing (breastfeeding counselling, growth appraisal) and new (maternal mental health) components of care. Mental health professionals in the Jimma team provided top-up training in both locations and surge support for individual cases in Jimma. Over time, some processes normalised, while other familiar activities, such as growth appraisal, and less familiar activities, such as mental health support, remained difficult. As the trial progressed, interviewed staff requested further training in mental health, child development assessment and less frequently performed research tasks.

The trial’s shared purpose and vision motivated research and health staff to provide quality care. Mentoring, supportive supervision, and peer support enhanced trial acceptability, research data quality, and better care. Study nurses and clinic staff learned together through collaboration, adapting and improving proficiency and efficiency. Getting to know each other through regular clinic visits and hands-on support helped foster a cooperative, non-threatening working environment. Professional development through the trial was seen as an incentive and benefit for clinic nurses and the research team.

### Possible explanations for RCT findings

Theories explaining RCT characteristics and six-month outcomes are presented in Figs 5a and 5b, detailed in S4 Table D, and summarised below. The figures and supplementary table also detail additional theories concerning developmental outcomes, the unmeasured impact of routine care, and unanticipated consequences.

**Fig 5a:**
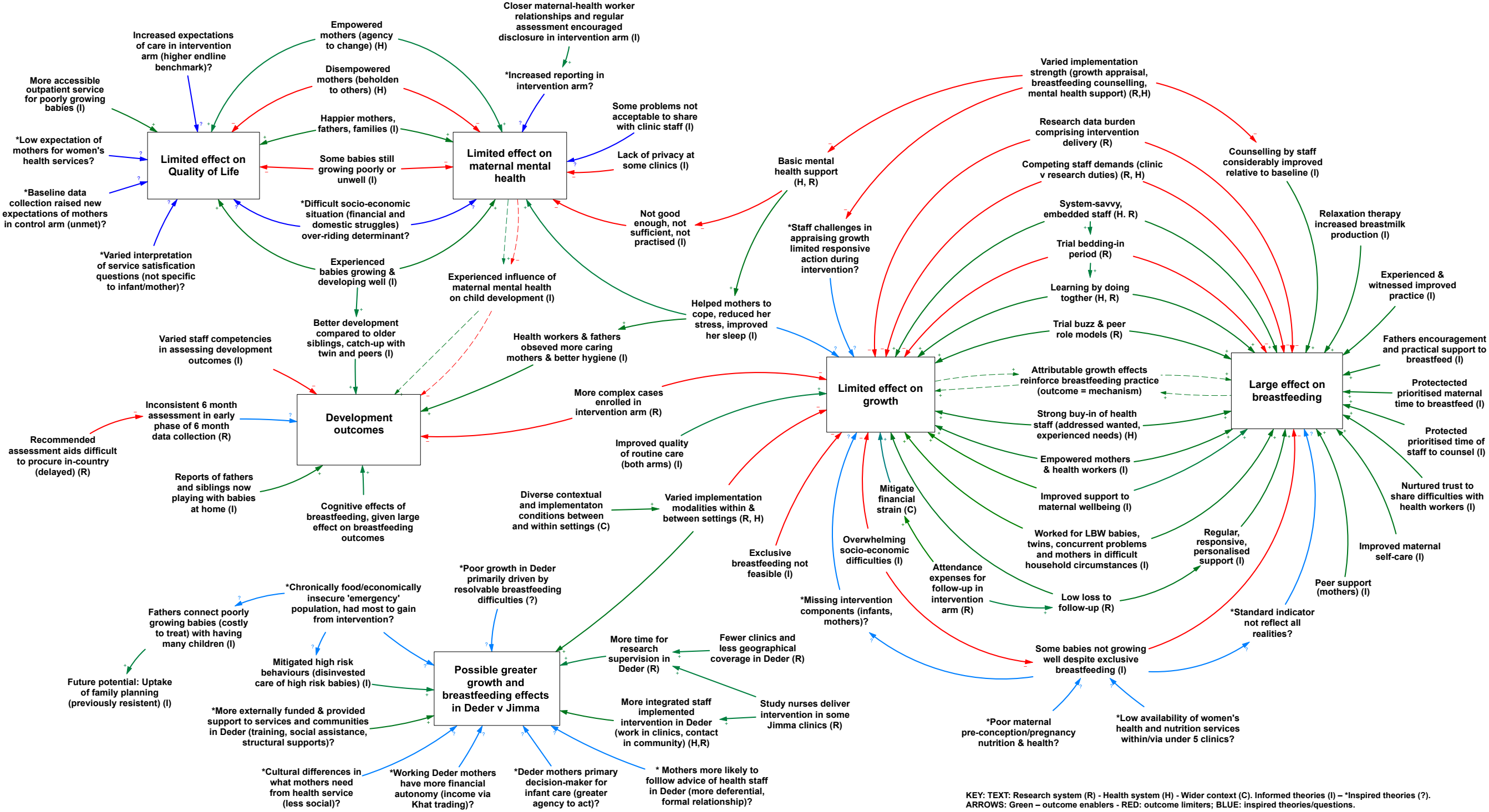
Evidence-informed and evidence-inspired* theories that may explain RCT findings (breastfeeding, growth, mental health, quality of life, development)

**Fig 5b:**
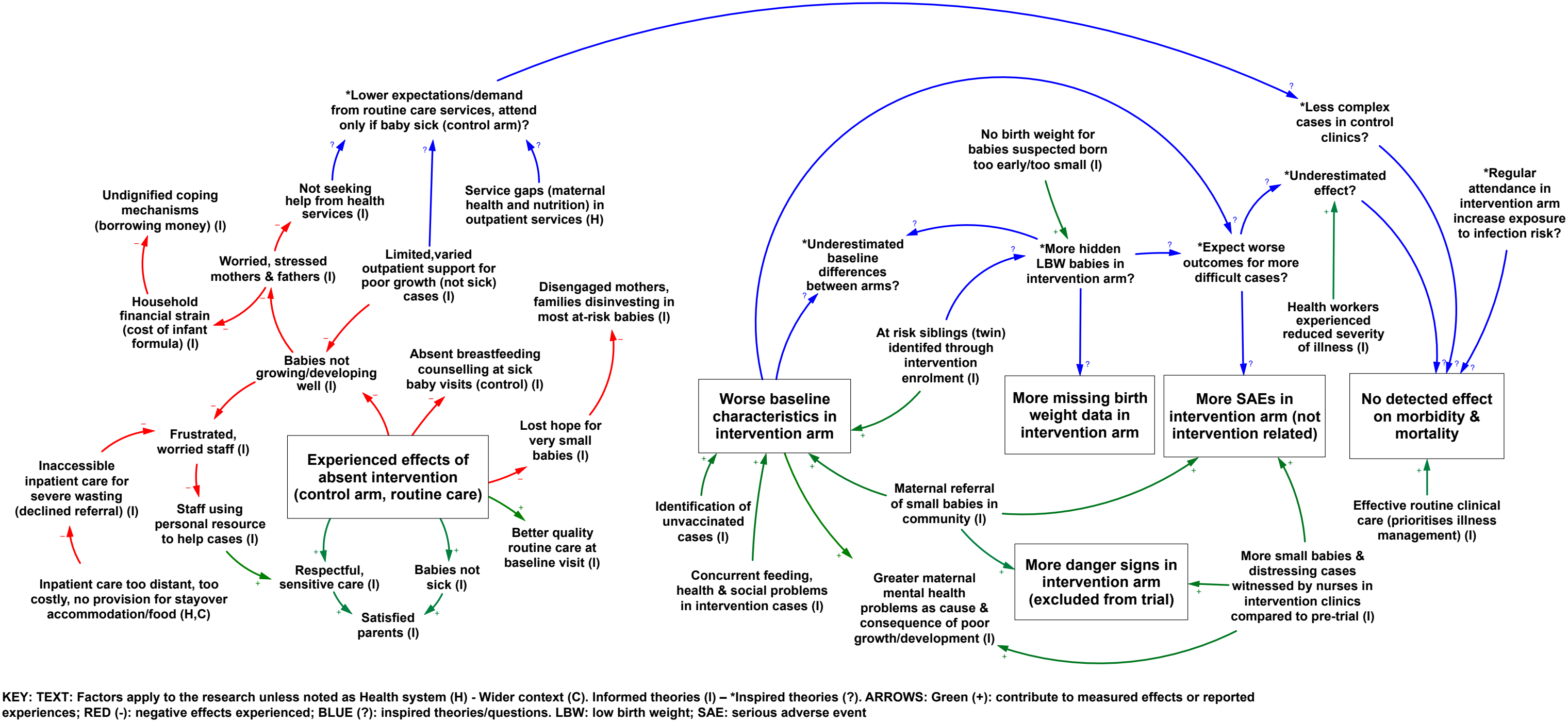
Evidence-informed and evidence-inspired* theories that may explain RCT findings (baseline characteristics, morbidity, mortality, unmeasured effects)

### Differences in baseline characteristics between study arms

We identified a pattern of more vulnerable and complex mother–infant cases being attracted to intervention clinics (e.g. very young infants, twins, unvaccinated infants, concurrent problems, maternal ill-health, adolescent motherhood, social isolation, extreme poverty and difficult life histories). Health workers reported seeing more very small infants and extreme cases in intervention clinics than before the trial. Mothers of poorly growing infants reported not previously seeking help because they did not understand the risks or did not think health workers could help them. Mothers who had positive experiences of the intervention referred very small or thin infants in their communities who were not accessing health services to intervention clinics. These factors may have contributed to infants in the intervention arm being smaller and more vulnerable at baseline than those in the control arm.

### Large effect on breastfeeding outcomes

Improved exclusive and predominant breastfeeding rates were more likely attributable to the synergistic effects of combining nutrition, medical and social components of the MAMI-CP than to breastfeeding counselling alone. Participant accounts highlighted the interactive effects of maternal mental health support, particularly the muscle relaxation technique, intensified family support, and mother’s agency to act.

### Limited effect on growth outcomes

Limited effects on measured growth outcomes may be attributable to the complex needs of more challenging cases enrolled in the intervention arm. Full and consistent implementation strength was not achieved for the most consequential intervention components – breastfeeding counselling, maternal mental health support and growth appraisal. Implementation strength was likely greater by the end of the trial. A pre-trial bedding-in period may have yielded greater effects within the trial timeline. Attendance reimbursements to mothers likely acted as social welfare assistance, both enabling and incentivising regular attendance and thereby contributing to intervention effects. Difficult socioeconomic circumstances sometimes countered intervention efforts but, in other instances, incentivised mothers to follow advice. We also found that wealth and education were not always protective. These mixed findings are consistent with the RCT finding of no clear association between household socioeconomic status and infant outcomes.

Maternal factors may have influenced infant growth outcomes. Access to other services by mothers was only reported in the context of postnatal complications/serious illness or practical challenges (e.g. attempt to make PSNP referral). Limited RCT effect on maternal mental health might both explain and reflect subdued growth effects (see below). Considering only current adolescent status may have underestimated the enduring influence of adolescent motherhood on maternal needs and empowerment, intervention fit and infant growth (S10 Cases A).

Among some infants whose parents were interviewed, including suspected LBW infants, twins and premature infants, birthweight was unknown; many were first identified as having problems through trial screening at their six-week vaccination visit. Enrolled mothers referred very small, young infants from their communities to clinics. These findings suggest a possible over-representation of infants with undocumented LBW in the intervention arm, potentially explaining the greater proportion of missing birthweight data and lower MUAC and WAZ at baseline.

### Larger effects in Deder compared to Jimma

Contextual differences may have contributed to greater effects on breastfeeding and growth outcomes in Deder. With fewer clinics and a smaller geographical area, logistics were simpler. In Deder, the intervention was mainly delivered by existing and new staff with established connections to colleagues and communities, conducive to more integrated and effective care. In contrast, study nurses in Jimma improved care quality and mentorship opportunities in some clinics, but their overall supervisory capacity was stretched. Interviews and field researcher reports indicated contextual differences in family size, maternal autonomy and paternal involvement that may have influenced outcomes. Additional theories explaining site differences are presented in Fig 5a (above) and detailed in S4 Table D.

### Similar mortality and morbidity outcomes between arms

This finding may reflect effective case management in control clinics, where routine services pragmatically prioritised the treatment of child illness. Mothers and fathers reported and appreciated sensitive, respectful care across both trial arms.

Some interviewed staff described severely wasted infants in intervention clinics who were referred to hospital but died shortly after admission. These accounts align with RCT findings that deaths in the intervention arm occurred sooner, were more often hospital-based and were more frequently attributed to malnutrition. Inpatient visits were also more frequent in the intervention arm.

### Limited effect on maternal mental health outcome

Limited RCT effects on mental health outcomes may reflect intervention-group mothers with higher needs, the limited availability of mental health services and contributing factors beyond intervention scope. Health workers described mothers as “emotionally distressed” by their infants’ poor growth (S11 Cases B). Some mothers reported feelings of shame, even when their infants had begun to grow well. Modest growth gains may have limited maternal mental health gains. A history of poor growth may have had a lingering negative impact on maternal mental wellbeing.

We found that maternal empowerment, reduced stress, improved rest and visible improvements in infant growth positively influenced maternal mental wellbeing. Basic mental health support and sensitive care did not resolve underlying problems but helped mothers cope and reportedly contributed to improved breastfeeding outcomes. Closer relationships and regular screening in intervention clinics fostered openness about mental health, normalising assessment and encouraging disclosure. However, some staff and mothers remained uncomfortable explicitly addressing mental health.

### Limited effect on quality of life outcome

Broader socioeconomic constraints may have limited intervention effects on quality of life. The intervention helped some participants cope and maximise their resourcefulness within existing circumstances but could not address deeper issues such as household poverty, family difficulties or limited maternal autonomy. Some mothers’ expectations and satisfaction with care may have shifted during the trial, shaped by exposure to new and impactful service components. Comprehensive baseline assessments may have raised expectations for routine care in control clinics that were not met. Mothers in the intervention arm may have applied higher standards when assessing care quality. The standard satisfaction question within the quality of life indicator did not distinguish between care for the mother and her infant, which may have influenced maternal responses.

### Development outcomes

The developmental catch-up reported by participants and attributed to the intervention is consistent with the significant intervention effect on infant developmental performance at six months, reported elsewhere. Conversely, delayed development was cited in interviews as evidence of inadequate infant progress and a source of parental concern.

## Discussion

This embedded process evaluation of a pragmatic, system-based RCT found that the MAMI-CP, an integrated approach for at-risk infants under six months and their mothers, was acceptable, feasible, valued and impactful in Ethiopia. Here we further interpret trial outcomes and suggest implications for policy, research and practice with a view to scalable sustainable care. Our findings, conclusions and recommendations are summarised in Figure 6.

**Fig 6:**
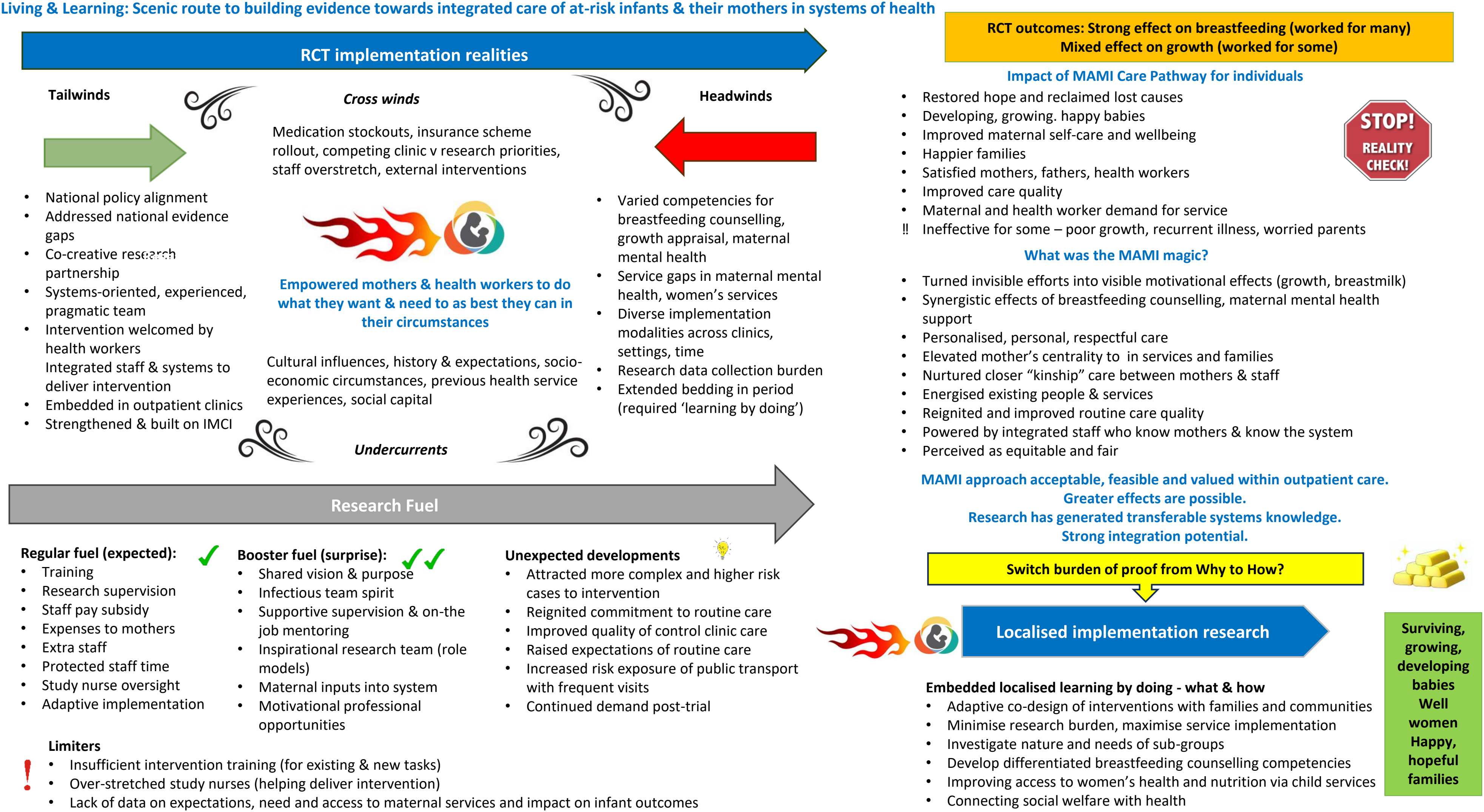
Overview of evaluation findings and implications for sustainable, scalable care.

Delivered through existing outpatient health services, our findings indicate positive effects of the intervention on infant growth, development, and maternal well-being. It combined health, nutritional and social dimensions of care that interacted for best effect [27]. The intervention addressed structural gaps in routine outpatient care and expanded the scope of services. Furthermore, integration of nutrition, health, and social components created a relational system of care that resonated with the lived realities of caregivers and providers. Mothers invested their increased social, cognitive, psychological and material capital [27] to look after themselves, care for their infants, and help each other. Health workers were empowered to overcome existing system constraints and deliver elements of care they had long deemed necessary but could not routinely do [17]. These enhancements had impact beyond those captured quantitatively in the trial. The approach elevated and strengthened maternal efforts, restored dignity, and was perceived as more equitable and just for families. Both mothers and health workers expressed a strong desire for continued implementation and concern for infants in its absence once the trial had ended.

Inspired by our data, we also suggest potential mechanisms that may have limited intervention effects or influenced RCT outcome measurement, which should be considered when interpreting trial findings. Modest growth effects may reflect more complex needs in the intervention arm, where participants may have required more intensive or additional support than was available. Poor infant growth could indicate poor maternal nutrition or health. If baseline imbalances were greater than accounted for in adjusted analyses (e.g., more undetected LBW infants), this might explain limited intervention effects on infant growth and maternal mental health outcomes. In such a scenario, similar morbidity outcomes across arms could mask a positive intervention impact that mitigated elevated risk associated with these higher risk groups. Living in a chronically higher-risk food insecure setting, Deder mothers and infants may have had more to gain from the intervention, potentially accounting for better outcomes in this setting [27]. Increased mental health reporting in the intervention arm, along with higher service expectations, may have confounded measured effects on mental health and quality of life. These questions are well suited for further investigation in future research.

The embedded trial served both as proof of principle (“does it work?”) and a test of scalability (“could it work?”). While competing research-intervention demands and broader system challenges likely constrained RCT effects, implementation remained grounded in real-world health service conditions. We identified mechanisms of action well suited to the integrated scale of community health services [28] and staff motivation [29]. Embedded health and research staff enabled context-specific adaptations that were both practical and transferable. The intervention functioned effectively as expanded IMCI, a feature central to its acceptability and feasibility among staff both before and during the trial [30].

Strengthening existing platforms, rather than introducing new or parallel interventions, provides a more viable and sustainable route to scale. The reignited staff commitment to routine tasks, such as growth appraisal, reported during the trial must now translate into renewed investment in systems of care, rather than pursuit of novel technical solutions. Without this, “readily assessable characteristics” for risk-differentiated care, already included in the MAMI-CP, will not be readily doable. [31] Strategies that fostered empowerment among health workers and caregivers produced sustained, multiplier effects. Investing in the informal health system to strengthen and leverage maternal and family capital [27] also present promising pathways to further reduce burdens on formal health services.

Our study had limitations. An embedded evaluation facilitated real-time learning, but may have introduced social desirability bias, particularly among participants familiar with the researchers. Interviews were conducted with parents available and willing, potentially underrepresenting families in greater hardship. Health workers may have inadvertently directed researchers to those likely to give favourable responses. Nevertheless, we employed strategies to mitigate these biases, including triangulating data sources, ensuring interviewer independence where possible, and conducting reflective team discussions to interpret findings critically within the context of potential bias. Involvement of co-researchers in global and national processes may have introduced interpretive bias but also strengthened interpretation through diverse perspectives and contextualised understanding.

Findings offer several key considerations for policymakers and programme implementers. First, improving infant nutrition and growth outcomes requires more than nutritional and medical interventions. Focusing on individual components without adequately incorporating maternal support risks limiting intervention impact and missing opportunities to reach more vulnerable women. Social coalition and support are integral to meeting the fundamental needs of infants and their mothers. Furthermore, feeding and growth outcomes, are not an end in themselves; what matters are functional outcomes, notably child development and maternal wellbeing. A reframing of how we approach and evaluate care for infants and their mothers is needed, embracing both an integrated, systems approach and a more holistic appraisal of intervention outcomes, encompassing developmental as well as anthropometric and morbidity outcomes [32, 33].

Second, who delivers care matters. Continuity of care requires continuity of people, not just successful inter-service referrals. Mothers and health workers valued closer, trusted relationships nurtured through regular contact and protected time which contributed to positive intervention effects. Not attending to the relational aspects of care risks reducing intervention impact. Filling service gaps with external personnel risks disempowering existing staff, failing to appreciate and draw on their tacit knowledge, and making care less personal and potentially less acceptable to mothers.

Third, the lack of accessible, comprehensive outpatient care for poorly growing infants has serious, often hidden consequences for families and health workers. The shortcomings we identified in routine services stemmed from structural constraints rather than individual failures. Staff expressed concern and frustration at being unable to meet the needs they witnessed, both before the trial and following its cessation. Our findings reinforce the need to broaden the scope of outpatient care for at-risk infants from birth and actively provide such care, including follow-through support for small and vulnerable newborns and management of uncomplicated cases of severe malnutrition.

Worldwide, policymakers are incorporating WHO 2023 recommendations into national malnutrition treatment guidelines and exploring wider health policy implications, including for IMCI. The MAMI-CP is referenced and applied in WHO/UNICEF implementation guidance [15]. It is also applicable across a range of related maternal and infant nutrition and health guidance, such as follow-up of small vulnerable newborns and nutrition support of sick infants; such application could help address important gaps and strengthen the consistency, continuity and impact of care [33].

Our study provides timely, contextualised and practical evidence to inform research priorities and approaches towards integrated, sustainable and scalable care. To support this endeavour, we have identified hypotheses for further testing through localised implementation research. The trial made a positive difference in the lives of mothers, families and health workers. It empowered mothers and health workers to act on their needs and aspirations within their circumstances and to work together for mutual benefit. Positive but varied RCT outcomes are explainable given individual characteristics, setting differences, implementation conditions and systems realities. Greater intervention scope and implementation strength are likely needed to achieve stronger effects, but implementation perfection is not a prerequisite for impact. On balance, our evidence justifies shifting the burden of proof from whether to pursue such an approach to how to implement it to best effect. Locally led implementation research across diverse settings, informed by embedded knowledge holders and dynamically conducted within health systems, is now needed to advance equitable care for at-risk infants under six months and their mothers.

## Data Availability

All relevant data are within the paper and its Supporting information files.

## Acknowledgements

We acknowledge and value the generous contributions of mothers, fathers, health workers and communities who participated in the study. We are grateful to the study nurses and wider research team for sharing critical insights and accommodating this study alongside delivery of the RCT. We also thank all those who contributed to national and subnational consultations, which greatly informed our analysis, interpretation of the evidence and preparation of this paper. To all, we recognise and deeply appreciate the trust you placed in us.

## Contributor statement

MM, MB, MA, EH, HB, CG-E, EB, MW, AA, TG, MK, and TS conceptualised the study. MM and TS developed the methodology. MM curated data. MM coordinated research activity with SG, MB, EH and MK. MM conducted a background evidence search. MM and SG performed the qualitative research. MM undertook initial and ongoing data analysis and synthesis. SG and TS validated the initial study. MB, MA, EH, HB, CG-E, EB, MW, TG, and MK undertook a critical review. MM wrote the initial draft, coordinated co-author review, prepared figures, tables, case stories, and supplementary material, and undertook the final edit. TS reviewed and edited draft. All authors reviewed and approved the final manuscript and had final responsibility for the decision to submit for publication. MK and MM acquired funding for the research.

## Cases 1: Personal examples of impactful care

### Difficult cases

*“The MAMI change is magical. I distinctly remember a mother with psychosocial problems whose infant was enrolled in the trial. The mother was very poor. Her husband died while she was pregnant. She has no means of living other than begging for food. She gave birth prematurely and her infant was very small. She hid her infant at home away from even her friends. She rarely talked with others and never attended vaccination visits. Fortunately, we identified the infant when she came to clinic when her baby was sick.*

*When she first came for vaccination, she had no baby clothes and was withdrawn. We personally collected used clothes for her infant. We convinced the mother to enrol the infant in MAMI care. I saw a great and surprising change in her infant due to the intervention. The infant growth improved and the mother’s wellbeing too. Despite her psychosocial problems, she was highly committed to attending and the fast growth of this infant surprised us.*

*The only bullet we had was counselling. The relaxation greatly helped to reduce her stress. As she improved, we reduced follow up from weekly to monthly. At six months endline, her baby did not fulfil malnutrition criteria.”*

***Clinic nurse, Intervention, Jimma, 516***

*“I know a mother who was enrolled because of her baby’s poor growth. Her husband had disappeared leaving his wife and child alone. The mother became very distressed, always worrying about how she could raise her baby, as she was fully economically dependent on him.*

*After she enrolled in the trial, she had follow-up and practiced the relaxation exercise. Following this, her mental condition improved significantly, and her infant gained weight rapidly. She started to have hope and to lovingly care for her baby.”*

***Clinic nurse, Intervention, Jimma, 503***

*“My daughter is very lucky she had a chance to be a part of this research. I have frequently attended and received help on how to care for her. I have no other option to help my child’s growth beyond what health workers advise me; I have no resource to access a higher health facility for treatment. My concern for my baby’s bad fate if I did not follow their recommendations really motivated me to follow their advice. Despite is both having problems, she is now growing very well which makes me happy.”*

***Mother, Intervention, Jimma, 507***

### A father’s involvement

*“My support to my wife increased with this child as he needed more maternal care. Because of my help, her work burden decreased, she was less stressed, and her confidence increased. In fact, the love we have for each other increased.*

*The best way to explain my experience of the intervention is my child started to walk independently, earlier than my older children. His weight has progressively increased and is very playful and happy. He has never been ill since he started it. Because of this, even the family members are very happy.”*

***Father, Intervention, Jimma, 517***

## Case 2: Personal example of restored lost hope

*“Before I began follow-up, my daughter was very small. I thought that she would not survive and so I gave her minimal care. I prioritized her brother for breastfeeding as he was bigger, and I thought he had a greater chance of surviving.*

*But since she enrolled in the trial, she has grown well and is now catching up with her twin brother. She is very healthy and has never been ill since. Her brother first sat without support and soon after, she did. Compared to my older children, she is the one who started to sit without help and she has crawled earlier than the others [the mother laughs and smiles]; I am very happy with her.”*

***Mother, Intervention, Deder, 601***

## Cases 3: Personal examples of less impactful care

### Intervention not enough

*“I am glad my babies (twins) are not sick but their growth is not good. The child of another woman born on the same day is crawling and trying to stand, but my babies are not which makes me unhappy. They are still thin compared to my other children at the same age.”*

***Mother, Control, Deder, 607***

*“Although I am happy with his growth, he is still far smaller than his twin. My happiness will be full if his growth approaches his twin.”*

***Mother, Intervention, Jimma, 504***

*“Since attending follow up sessions, there is a big difference in his growth, but I am still not content with his change. He has had repeated illness including common cold, cough, skin infection, and diarrhoea at different times.”*

***Father, Intervention, Jimma, 520***

*“In my routine job, I often face mothers with twin babies complaining of inadequate breastmilk. The MAMI intervention solved this for many but not all mothers. For example, I know of one set of twins enrolled in the intervention. The growth of one twin is improving but the other is not. There is no guidance in any manual on what to do about this.”*

***Clinic nurse, Intervention, Deder, 603***

### Exclusive breastfeeding/breastmilk not feasible

*“I encountered mothers who spent the whole day at work with her baby under the care of others. Her household conditions do not allow her to express and store breastmilk.”*

***Clinic nurse, Intervention, Deder, 603***

*“One of our enrolled infants is using infant formula milk [supplied via clinic]. The caregiver [grandmother] was combining animal milk with thin porridge. We advised her to use formula milk but she could not afford it as it is too expensive.”*

***Clinic nurse, Intervention, Deder, 603***

### Varied uptake

*“Most mothers were receptive to our advice. Some mothers are more resistant, but I think this relates to difficult personal circumstances rather than them refusing care**.”***

***Study nurse, Intervention, Jimma, 701***

### Still malnourished at 6 months

*“There were a few cases that improved in growth through the intervention but fulfilled severe malnutrition criteria at 6-month endline assessment. The were referred to the Outpatient Therapeutic Programme (OTP).”*

***Clinic nurse, Intervention, Jimma, 519***

### Very challenging circumstances

*“I remember an infant that was attending clinic even before the trial began. The infant was born preterm in our clinic and has a congenital anomaly. The adolescent mother is very poor. She was disturbed by the condition of her infant and did not want to expose her baby in front of others. While the baby’s physical growth was going well, she was developmentally delayed.*

*Whenever such an infant comes to our clinic, we counsel on breastfeeding and refer them for specialized medical support. But I don’t think doing this is enough for such mothers. We should at least address the economic issues - due to lack of transportation cost, this mother did not visit the specialized service. There is no existing structural linkage for social assistance to mothers in our area.”*

***Clinic nurse, Intervention, Jimma, 500***

## Supporting information

**S1 Table A:** Consolidated criteria for reporting qualitative studies (COREQ): Checklist Developed from: Tong A, Sainsbury P, Craig J. Consolidated criteria for reporting qualitative research (COREQ): a 32-item checklist for interviews and focus groups. *International Journal for Quality in Health Care*. 2007. Volume 19, Number 6: pp. 349 – 357.

| **No. Item** | **Guide questions/description** | **Reported on Page #** |
|---|---|---|
| **Domain 1: Research team and reflexivity** |  |  |
| ***Personal Characteristics*** |  |  |
| 1. Interviewer/facilitator | Which author/s conducted the interview or focus group? | P5. Field researcher (SG) conducted 38 interviews, lead researcher (MM) conducted two interviews. |
| 2. Credentials | What were the researcher’s credentials? E.g. PhD, MD | P1, highest qualification of MM (PhD) and SG (MSc). Co-author credentials also on P1. Both MM and SG were PhD candidates during course of research enabled through the MAMI RISE research. S 14 Box C: Researcher positionality, reflexivity and equitable partnership statement. Contributor statement. |
| 3. Occupation | What was their occupation at the time of the study? | P1. MM: Technical Director, ENN and PhD candidate, LSHTM. SG: Study nurse, MAMI Care Pathway RCT, Lecturer at Jimma University, PhD Candidate. |
| 4. Gender | Was the researcher male or female? | P10. Field researcher (SG)– male; lead researcher (MM) – female. |
| 5. Experience and training | What experience or training did the researcher have? | P14. S 14 Box C: Researcher positionality, reflexivity and equitable partnership statement. Lead researcher (MM) experience in qualitative research appraisal and review (25 years international work in implementation evidence generation and exchange) and PhD Candidate (LSHTM). MM completed two training workshops on training on realist methodology (2023, 2024). Field researcher (SG) experienced clinical nurse in Ethiopia, in qualitative research in fields of maternal mental health and in child development. SG a PhD candidate. SG completed realist interviewing technique training (2023).<br>Both MM and SG were lead/field researcher for a pre-trial feasibility study. SG was also a study nurse for the MAMI CP RCT and provided research supervision and occasional direct implementation support to manage specific cases in Jimma and capacity development on mental health for the intervention arm.<br>MM and MK co-conceptualised and have overseen global development of the MAMI CP Package (global resource) tested in the RCT. Both have been directly involved in the development of WHO policy guidelines, including 2013 and 2023 malnutrition guidelines. |
| ***Relationship with participants*** |  |  |
| 6. Relationship established | Was a relationship established prior to study commencement? | Lead researcher (MM) had previously met both study nurses whom she interviewed. Field researcher (SG) knew study nurses as colleagues and knew some health workers in Jimma through his role as study nurse. Field researcher had met but had not worked with study nurses and did not know health workers in Deder. Field researcher had not met any of the mothers, fathers, or health workers before they were interviewed in the study. |
| 7. Participant knowledge of the interviewer | What did the participants know about the researcher? e.g. personal goals, reasons for doing the research | P10. Methods. Interviewees were provided with verbal and written information on purpose of research, nature of interview and researcher involvement in the trial and credentials and written consent secured before interviews were conducted. |
| 8. Interviewer characteristics | What characteristics were reported about the inter viewer/facilitator?<br>e.g. Bias, assumptions, reasons and interests in the research topic | P10. Methods. Interviewees were provided with verbal and written information on purpose of research, nature of interview and researcher involvement in the trial and credentials. |
| **Domain 2: study design** |  |  |
| ***Theoretical framework*** |  |  |
| 9. Methodological orientation and Theory | What methodological orientation was stated to underpin the study? e.g. grounded theory, discourse analysis, ethnography, phenomenology, content analysis | P1. Title. P3 Abstract. P8-11. Methods. Realist-informed process-evaluation. Theory driven approach, development evidenced in Figs 1a, 1b, 2. We used inductive and deductive reasoning, intuition, hunches and expertise (retroduction). P12 Results Contributory analysis reflected in how health and research systems mechanisms contributed to effects (Table 1, Figs 3,4, 5a and 5b, S3 Table C). |
| ***Participant selection*** |  |  |
| 10. Sampling | How were participants selected? e.g. purposive, convenience, consecutive, snowball | P3, P10. Methods. We used purposive sampling to capture diverse experiences and participant characteristics, and convenience sampling for feasibility reasons (what was possible with resources available to the research study). |
| 11. Method of approach | How were participants approached? e.g. face-to-face, telephone, mail, email | P10. Methods. Clinic nurses, study nurses and the field researcher identified interviewees and invited participation. Informed, written consent was secured in person before each interview. |
| 12. Sample size | How many participants were in the study? | 40 |
| 13. Non-participation | How many people refused to participate or dropped out? Reasons? | It was not possible to ascertain how many refused to participate as initial invitations were opportunistic and informal across the study team (see also Q.10). We had one known case that the field researcher approached and secured verabal consent to conduct interview. However the interview did not happen (faiture to come for interview despite reschedule and attempted follow up by phone). No reason was given but this was a mother who had very difficult personal circumstances. |
| ***Setting*** |  |  |
| 14. Setting of data collection | Where was the data collected? e.g. home, clinic, workplace | P10. Methods. Private in-person interviews were conducted by the field researcher in English, Amharic or Afan Oromo at health centres or Jimma University (study nurses) and the lead researcher in English at Jimma University. It was not logistically feasible to offer interviews at the homes of interviewees. For some individuals, it may not have been practical or acceptable. |
| 15. Presence of non-participants | Was anyone else present besides the participants and researchers? | P10. Methods. Interviews conducted in private. |
| 16. Description of sample | What are the important characteristics of the sample? e.g. demographic data, date | P9. Fig 2. |
| ***Data collection*** |  |  |
| 17. Interview guide | Were questions, prompts, guides provided by the authors? Was it pilot tested? | P10. Methods. Initial interview guides collaboratively developed, translated, piloted and evolved to respond to emerging issues through interviews. |
| 18. Repeat interviews | Were repeat interviews carried out? If yes, how many? | No. |
| 19. Audio/visual recording | Did the research use audio or visual recording to collect the data? | P10. Methods. Field researcher - audio recording and directly transcribed audio to English. It was not possible (resources) to first transcribe in interviewee language and then translate to English and to conduct reverse translation. Direct transcription to English is common practice for other qualitative research at Jimma University. Lead researcher – written notes in English. |
| 20. Field notes | Were field notes made during and/or after the interview or focus group? | P10. Methods. Field/lead researcher made notes during and after interview. |
| 21. Duration | What was the duration of the interviews or focus group? | 1 hour |
| 22. Data saturation | Was data saturation discussed? | Yes. P8. Methods. Data saturation was not sought but data diversity was. |
| 23. Transcripts returned | Were transcripts returned to participants for comment and/or correction? | No |
| **Domain 3: analysis and findings** |  |  |
| ***Data analysis*** |  |  |
| 24. Number of data coders | How many data coders coded the data? | P10-11. Methods. Coding conducted by 1 researcher (MM) and cross-checked with two co-researchers (SG, MMG). Emerging issues and analysis periodically checked with co-researchers (regular team meetings, scheduled in-person/zoom meeting update). |
| 25. Description of the coding tree | Did authors provide a description of the coding tree? | No |
| 26. Derivation of themes | Were themes identified in advance or derived from the data? | Themes were both identified in advance (initial Programme Theory, Figs 1a,1b and 2) and derived from data (e.g. empowerment not formally measured but emerged as a theme, Figs 3 and 4). |
| 27. Software | What software, if applicable, was used to manage the data? | NVIVO |
| 28. Participant checking | Did participants provide feedback on the findings? | No |
| ***Reporting*** |  |  |
| 29. Quotations presented | Were participant quotations presented to illustrate the themes/findings? Was each quotation identified? e.g. participant number | Yes. P12-23. Results. Quotations included in Figs 3,4,5a,5b, Cases 1-3 and in Additional information – supplementary figures, tables, content and cases).<br>Unique identifier assigned to individual quotes. Those quoted in narrative without identifier are quoted and uniquely identified elsewhere. |
| 30. Data and findings consistent | Was there consistency between the data presented and the findings? | Yes. P5-7. Introduction. Specifies scope of the paper to explain data presented and the analytical lens applied to the findings. Includes headline summary of RCT outcomes that are explained through data in results section. P12-23. Results evidenced by illustrative cases, figures and supporting supplementary material with cross-referencing in narrative/tables. |
| 31. Clarity of major themes | Were major themes clearly presented in the findings? | Yes. P12-23. Results. Mechanisms of action relative to the RCT findings presented in narrative and in Figs 5a and 5b. Empowerment themes presented in Figs 3 and 4. |
| 32. Clarity of minor themes | Is there a description of diverse cases or discussion of minor themes? | Yes. P10-12. Methods. Consideration reflected in counter-programme theories (S6 Content A). P12-23. Results. In narrative and cases include exceptions, poor individual outcomes in both control and intervention arms. Include weaknesses as well as strengths with research and health system processes (narrative, S. Table C, Figures 5a and 5b). Included unintended possible negative consequences of the trial (Figures 3 and 4, S3 Table C). |

**S2 Table B:** Mother-infant focused mechanisms of action towards RCT Outcomes.

|  | ***If*** | ***Then*** | ***Because*** | **RCT outcome indicators at 6 months of age** |
|---|---|---|---|---|
| Assessment i | An infant and mother’s risk is assessed at every health contact to 6 months of age | Mothers and infants will receive prompt support | A mother will not have to identify and present with a problem which may delay presentation/seek alternative care first | Infant growth at 6 months<br>Infant morbidity<br>Infant development<sup>a</sup> |
|  | An infant’s health and growth are routinely assessed to 6 months of age | Infants will have less severe and more infrequent sick episodes | A mother will already be in contact with the health services and she will access prompt support, treatment | Infant growth at 6 months<br>Infant morbidity<br>Infant development |
|  | A mother’s health and nutrition are assessed | She will be more able to feed and care for her baby | Her personal health and nutrition problems are recognised and addressed | Maternal Mental Health<sup>b</sup><br>Maternal Quality of Life<sup>c</sup> |
| Treatment & Support | A mother receives skilled breastfeeding support | She will practice exclusive breastfeeding | She is supported to address her specific problems | Breastfeeding status |
|  | A mother receives support for her mental wellbeing | She will feel and be more able to feed and care for her baby | She is provided with strategies to help cope with her personal circumstances | Maternal Mental Health<br>Quality of Life |
|  | An ill or malnourished mother accesses health and nutrition support | She will feel, and be, more able to feed and care for her baby | She is physically well | Quality of Life |
|  | A mother receives advice on her baby’s sleep and crying patterns | She will not introduce risky feeding practices to help her baby sleep more or cry less | She understands what typical patterns for babies are | Breastfeeding status<br>Maternal Mental Health<br>Maternal Quality of Life<br>Sleep assessment |
|  | A mother receives advice on age-appropriate complementary feeding | She will not introduce complementary foods early | She understands the risks of doing so | Breastfeeding status |
|  | A father is engaged in the care of his baby | He will support the mother to implement advice, attend appointments and attend to her health and nutrition needs | He will understand the value of the intervention in the well-being of his baby | Maternal Quality of Life |
|  | A mother is supported by her family to care for her baby | She can attend appointments and implement advice | She will have time, energy and agency to care for her baby | Infant growth at 6 months<br>Infant morbidity<br>Breastfeeding status<br>Infant development |
| Service | A mother receives respectful care | She will seek and attend services | Her positive experiences encourage her to do so | Maternal Mental Health<br>Maternal Quality of Life |
|  | Care is available in an outpatient setting | Mothers will attend follow-up appointments | Care is more accessible and less costly than inpatient care | Infant growth at 6 months<br>Infant morbidity<br>Infant development |

<sup>a</sup> Denver Developmental Screening Test (DDST-II), localised version
<sup>b</sup> Patient Health Questionnaire (PHQ) 9
<sup>c</sup> WHO Quality of Life Brief Questionnaire, localised version

**S3.Table C:** Implementation conditions during RCT.

| **Intended inputs & processes** | **Implementation realities** |
|---|---|
| Structural supports | Top up staff pay, surge staff, protected time, more space, and functional equipment removed predicted barriers to routine care practice and helped accommodate added intervention and research components.<br>Unanticipated practical problems related to equipment emerged (scales not working, batteries, bar codes, accessing development assessment, half of phones, charging). These were addressed but took time to sort. Some practical/administrative problems required compensatory action and overstretch of the senior research team to resolve.<br>Peak times and demands varied by clinic. Peak flow days sometimes stretched staffing, despite adequate overall staff ratios, requiring study nurse surge support for both research and health care activities. Vaccination days proved a prime time to identify cases (most enrolled at 6 weeks vaccination) but given high throughput, made individual case management difficult. Clinic and research staff initiative informed practical adaptations to address these, e.g. on enrolment days, prioritising research data collection and addressing any immediate critical concerns, with follow up scheduled within a week to initiate the full package. As more cases were enrolled in care, clinics got busier with repeat follow up creating some initial bottlenecks on ‘MAMI’ days. Some assigned special MAMI review days for follow up separate from enrolment/vaccination days and group work (such as maternal relaxation). Scheduling different follow up times with mothers often did not work since mothers still attended when it was possible for them, such as arriving together in the morning (Jimma) or towards the end of day after market (Deder).<br>Providing private space for sensitive conversations was not always possible. Health workers in Deder felt mothers were happy to share anything with them and didn’t need private space to do so. Mothers in Deder expressed being less likely to share concerns about sensitive domestic issues and beyond what they thought was directly related to infant health; wider factors were considered beyond their power to affect or not their business. In Deder, mothers appeared more deferential to clinic nurses (health workers: “*they will do what we say”; mothers: “we will do what they say”*).<br>Batching babies for weight measurement was used for efficiency in some clinics. Some mothers were not comfortable removing clothing from their babies (for weighing) in front people they didn’t know; private weight measurement was not possible in any clinics. |
| Provide training to all staff and study nurses on research data collection and processes | One week of pre-trial training was provided to all control and intervention sites. Training on research processes was prioritised. There was much ‘learning by doing’ in the early implementation (bedding-in) phase on putting the intended processes into practice.<br>Data collection was required both for research purposes and for case management. Emphasis on the importance of research data quality led some staff to prioritise research data over case management data in the early implementation phase; for example, important contextual information on a mother’s situation was not recorded on her card as it would be “inconsistent with the research data”. This was addressed through supportive supervision.<br>Over time, practical adjustments were made to most efficiently deliver research and care. For example, in Jimma, first visits evolved to focus on research data collection and provide targeted support on any urgent issue. A follow-up appointment was scheduled soon after to comprehensively apply the full intervention assessment and support.<br>Staff became more proficient and efficient in research data collection over time. Some requested refresher training given elapsed time since initial training or for areas they were less secure in (e.g. child development).<br>In both control and intervention sites, staff indicated that research data collection and processes (such as repeat anthropometric measurement) may impact on time and energy of both staff and mothers to engage in the intervention component. |
| Deliver refresher training on existing relevant local guidelines (control & intervention) | The extent of pre-trial refresher training was limited to 1 day training on IMCI and breastfeeding counselling. Baseline competencies were varied and lower than expected for breastfeeding counselling. In Deder, Global Health Media videos on breastfeeding were used to support implementation (already in use by GOAL to support MAMI Care Pathway implementation in Gambella refugee camps). |
| Develop & deliver training on additional components of MAMI Care Pathway to health workers in intervention sites. | Growth measurement improved across all clinics in accuracy and consistency, however the research team observed that appraisal of growth remained difficult for staff (plotting accurate, frequent weights on small charts, calculating age using two calendars (Ethiopian Julian calendar for practice, international Gregorian calendar for research), interpreting growth trajectories and what actions to take).<br>Pre-trial, training was provided to intervention clinic staff on the additional components of the MAMI Care Pathway. The most notable novel component was on maternal mental health assessment and support. We expected gaps and variation in confidence and competency since this did not exist in local guidance and training. It was not possible to provide the extent of training warranted in this context. During the trial, opportunistic training and on the job mentoring was provided in some Jimma clinics by the two mental health specialists in the Jimma team. A short video of the maternal relaxation technique was developed to share across all study sites.<br>Additional training on breastfeeding counselling was provided during the trial, in response to observed variations in staff competencies. A national experienced breastfeeding trainer was identified by the international team. It was difficult to identify national breastfeeding trainers. There is no national register of trained individuals. There was no information available on those trained by United Nations and international agencies in-country. |
| Provide research study nurses to oversee and support research implementation, | The degree and nature of supportive supervision varied greatly by clinic depending on individual staff capacities. In the intervention clinics to varying degrees, study staff support extended beyond oversight and support to research processes to deliver intervention components. This was largely in response to shortfalls in clinic staff capacity. Some staff were frustrated by being limited or not able to commit to the MAMI research due to competing routine care demands. The ‘hand on’ support of study nurses was highly appreciated by clinic nurses. The study nurses were experienced in clinical practice to varying degrees.<br>Across both settings, study nurses periodically stepped in as surge support on peak attendance days. In Jimma, due to shortfalls in clinic staff capacity due to staff turnover/sickness/overstretch, it was necessary for study nurses to routinely work alongside the clinic nurse to deliver the intervention. In Deder, emerging capacity gaps were met by securing more time of/extra clinic nurses. Care was likely more integrated in Deder as a result (staff working in the system, knew processes and colleagues, informal contact with mothers in the community). However, study nurses in Jimma embedded quickly, worked together with clinic staff and were not distinguished from them by mothers who reported respectful, sensitive care.<br>*“My relationship with the health workers is very good. They explain everything they are doing, even why they are removing the baby’s diaper. I especially appreciate the nurse who engaged with us in the MAMI intervention. He approached us like a member of his family rather than as a patient. He is so committed and working from his heart. When my baby defected and urinated on him, he cleaned the baby and changed the diaper. Never has he displayed a bad reaction to us. “Mother, Intervention, Jimma, 507*<br>In Jimma, direct involvement of study nurses likely improved implementation strength in these clinics but meant they were less available to provide research oversight to other clinics. More remote clinics were most likely to have less oversight. The difference in adaptive approach to capacity gaps between Deder and Jimma may reflect the research team profile as well as the clinic contexts. In Jimma, the team was led by an experienced practising paediatrician who had a ‘hands on’ approach and responded accordingly through study nurse redeployment. In Deder, the team was led by a non-clinical NGO programme manager with a more ‘hands off’ support role to clinic capacity support.<br>To facilitate real time learning and adaptation, the Jimma research lead initiated Saturday morning study team meetings to reflect on experiences and challenges through the week and together figure how to resolve them. The meeting time was used to do training updates in response to needs and to share in real-time any issues emerging from evaluation interviews (both implementation challenges/concerns and positive feedback). |
| Provide technical support to health facility data collection & management. | Responsive, practical support to clinic nurses helped secure and sustain quality data collection.<br>Research data collection took a lot of time, especially for first enrolment. This significantly affected length of time mothers were at clinic, often requiring 3 hours or more. As this was first contact with mothers to identify cases, they had not planned for such an extended visit. Complaints in the early stages were addressed by explaining the reasons to mothers. Health workers reported complaints greatly reduced, mothers reported long clinic visits but that it was worth it for the care received, and the ‘cost’ countered to varying degrees, by the expenses payment to attend.<br>The research burden was high and may have sometimes compromised the intervention, especially in the early phase. Bedding in of the trial in clinics took longer than anticipated as nurses navigated how to practically combine intervention and research activities (not addressed in training). With time, processes became more efficient but were still time-consuming which staff attributed especially to the research processes. Study nurses stepped in to varying degrees to provide surge support to the research processes. |
|  | Research requirements sometimes conflicted with health clinic responsibilities that were resolved by pragmatic, sensitive negotiation with clinic staff and managers.<br>Early phase glitches with data collection software and tablets were resolved. Data was backed up remotely from tablets. Difficulties with internet connection and charging tablets at clinics (e.g. power shortages) meant this sometimes happened at the end of the day and took additional staff time to do. |
| Undertake active defaulter follow-up. | Mothers and staff reported successful follow up of defaulters through mobile phone follow up, health extension workers and sometimes personal follow-up by clinic nurses. Some clinic nurses used personal resources (mobile phone, transport, personal time) to follow up cases. The health extension programme scope and activity level varied across clinics and settings. It was more active and connected with clinics in Deder. Some health extension workers flagged they were not receiving any additional payment as part of the trial to do follow up of research participants. |
| **Assumptions** | **Implementation realities and reflections** |
| Health staff have the permission, time and motivation to participate in the trial. | Some clinic staff initially identified to participate in the research did not have the time to participate in the trial due to changes in staff availability (sickness, turnover). Some were able to negotiate or figure better ways of working, others could not and needed to step back from the trial. In Deder, capacity gaps were more often met by securing more clinic nurses while in Jimma, the study nurses stepped in to directly provide the intervention (see above). Time for Jimma study nurses to bed into existing services may have initially affected implementation strength in some Jimma clinics.<br>Some intervention clinic staff reported being stressed by demands of juggling competing demands, prompting some to step away from their role in the trial (substituted by study nurse) while others were able to resolve issues. When stretched, some prioritised research activities over routine duties (e.g. routine care cases having to wait longer).<br>The top up payment to staff to undertake extra duties was appreciated but some felt it was not enough. Some felt it unfair that all staff were paid the same despite some working a lot harder than others. Reflecting this, in Jimma, staff top ups were re-adjusted to a scale to reflect the degree of involvement.<br>Some administrative glitches in staff top up payments in Deder (beyond the research teams’ control) led to discontent and negatively affected research/clinic team relations for a short period but were resolved.<br>Since the research was not paying the full salaries of the clinic nurses, the clinic management had primary decision-making authority and on what they did. This meant that activities such as vaccination campaigns were prioritised and led to some temporary interruption in clinic-based activities. |
| Mothers and fathers choose to participate in the trial. | Enrolment numbers through the first half of the trial was lower than predicted based on formative work. This was due to low case identification rather than families declining to take part. Increased use of health extension workers to spread the word, especially in Deder where they were most active, helped increase enrolment.<br>Amongst identified cases, there was good uptake into the trial across sites. Mothers were interested to participate and both mothers and fathers valued the information provided on both the study and the rationale behind the care they were provided with e.g. how breastfeeding works.<br>Some mothers demanded shorter appointments with health workers due to external commitments; others accepted long visits (necessary, payment helped, social contact).<br>One health professional mother was self-conscious about being enrolled in the trial and kept their attendance secret, even when their baby was improving. Some may have been stigmatised by community members for attending (implying blame for having a small baby). |
| Provision of locally approved expense costs to mothers will be adequate compensation to attend trial follow up visits | Expense payments were made to all mothers to attend research appointments and follow up care in the intervention arm (payment per visit). There were some time-limited administrative glitches in Deder where cash flow difficulties in clinics meant mothers had to return a separate time to receive payment that caused discontent but they continued to attend.<br>Mothers valued the expense payment provided for each follow up. When directly asked, most said they would still attend if not provided, in the interests of their baby’s wellbeing but some said it would be more difficult due to opportunity or direct (transport/food/water) to attend. Some had no transport costs (walked) but still reported the payment as inadequate. Some reported other mothers may be incentivised by financial payment and would not attend in its absence. Some mothers were not happy with reduced visit frequency as her baby improved as this meant she got less payment (an amount was paid per visit). Payments acted as an incentive for some mothers to self-present for screening. |
|  | In the early phase, there were rumours that payments were being made to ‘buy’ babies who would be taken by the research team; families and communities were rapidly reassured.<br>During the early intervention phase, mothers initially complained about long waiting times, but these were resolved once reasons were explained (research), improved efficiencies in clinics, and likely benefits were felt (infant growth, maternal wellbeing) and provided (expense payments). |
| Provision of travel costs will enable successful referral to inpatient care. | There were no challenges reported in effecting inpatient referral of enrolled cases during the trial.<br>In general, some health workers reported lack of communication following referral. They often do not know what happens and there is no re-referral back unless related to a medical condition requiring continued medication. Some staff reported challenges in mothers attending referral due to costs of doing so. Some families did not accept referral due to previous bad experiences and staff also avoided some hospitals that may closer but poor service experiences.<br>While inpatient treatment was available at some specialised clinics closer to home, lack of accommodation and food facility meant it was often not feasible to stay. For some, hospital referral for malnutrition treatment was a sign of lost hope. For others, they appreciated cases could be managed in outpatient care but that relied on home care that needed family resource which they did not have.<br>Several cases were identified in both settings that required infant formula. Supply via clinics was not available in practice as recommended by local protocols and was too costly for families, leading to unsafe practices (alternative foods, over-dilution). Hence provision was anonymously resourced by individual research team members and supplied directly via clinics with close clinical supervision. |
| The required intensity of delivery of the intervention is adequate and sustained through the trial | Implementation strength likely varied greatly within and across sites. It was notably limited for breastfeeding counselling and maternal mental health assessment and support. It is likely training and supportive supervision were insufficient to provide the necessary and consistent intensity.<br>Anthropometric measurement was likely adequate and consistent, however interpretation of growth data varied and many staff found difficult to do.<br>The Jimma sites relied heavily on the mental health expertise of two of the team to support assessment and support to particularly challenging cases. This was not feasible to comprehensively provide to all and this expertise was not directly available in the Deder site.<br>Implementation strength was likely less in the early (bedding in) stage of the trial. Many staff and nurses reported improved efficiencies and competencies with time. Study nurses reported considerable variation in staff capacity across and within clinics.<br>The study implementation period was extended to allow for the initial slower than expected enrolment rate. From interviews in Phase 3 (closing stages/post completion of the trial intervention) there were no signs of study fatigue; health workers were disappointed that it had stopped, missing the support of the research team to their daily work.<br>The extended trial implementation period (due to lower recruitment rate than expected) may have enabled practice improvement but also created more distance from initial training; some requested more top up training during interviews (child development assessment, maternal mental health).<br>Decisions on adaptations to how the trial was implemented in clinics were led by the local research leads who lived and worked in the research areas, in consultation with the international team and closely working with study nurses and clinic nurses.<br>There were greater contextual differences and more varied adaptive responses than anticipated. The embedded researchers may have influenced the nature of adaptative approaches provided in different settings (clinical research team in Jimma directly providing clinical and intervention care; project management (NGO) team in Deder, employing a more hands-off supervisory role. Clinics appeared less busy in Deder compared to Jimma. In Jimma, research supervision was more stretched across a bigger geographical area.<br>The trial may have got more buy-in (see below) as it was externally supported; this may be due extra material resources, more accountability tracking (monitoring) and more novel initiatives. Some staff were frustrated by short-term external initiatives that diverted time and investment away from routine care. |
|  | *“You know things get more attention when there is an involvement of donors in the programme. IMNCI was given higher attention whenever the donors were supporting and monitoring implementation of the programme. Since they stopped, no one is looking after its implementation.” Study nurse, Intervention, Deder, 612* |
| There is no contamination between control and intervention sites | The research process likely influenced control clinic routine care (see S9 Box B, S13 Case D).<br>Interviewed study nurses overseeing control clinics described what they had heard from their colleagues overseeing intervention clinics. |
| There are no changes in relevant local/national guidelines/new research or intervention initiatives in the research sites during the trial period | A series of vaccination campaigns in Deder did not affect physical access to clinics but clinic staff were redeployed to mobile units and were not available at the centres, leading to short term reduced service that was quickly resolved.<br>There were some external initiatives that may have affected risk profiles/implementation fidelity/strength/uptake in some clinics/areas (family planning, adolescent pregnancy reduction, financial target incentives for improved health care, complementary feeding promotion to staff by coffee employer as part of social responsibility).<br>In Jimma, rollout of a government community health insurance scheme rollout temporarily reduced some clinic attendance (reduced screening opportunity. This happened as those without insurance coverage were advised by some staff not to attend clinics and therefore families did not attend for vaccination.<br>The insurance rollout increased service demand and prompted some medication stockouts. Intended arrangements with private pharmacies to step in were not in place meaning families still had to pay for medications leading to dissatisfaction. However, mothers saw this as a system failure and did not blame the clinic nurses. It did not compromise their care relationship.<br>For some, while the insurance scheme was more economical overall, the requirement to pay the annual premium in one lump sum was not feasible for some due to inadequate cash flow.<br>*“I am paid about 4000 birr a month and the price of teff that we consume for a month is 2000 birr. On top of this we have other household food expenditure. So, how I can pay about 1050 birr to become a member of the health insurance? How can I survive without food, if I do that?” Father, Intervention, Jimma, 520* |
| There is no change in physical access to health services/centres during trial implementation | One clinic burned down during the trial but access to services was rapidly restored and limited data loss (lost physical files were electronically backed up). |
| **Added dimensions** | **Implementation realities** |
| Trial buzz and buy-in | The buzz of the trial’s shared purpose and vision motivated staff to deliver and sustain quality care. The supportive, approachable national research term leadership, inclusive research team dynamic and individuals’ commitment was influential on care; study nurses followed their example when it came to supporting clinic nurses during the trial.<br>The nature of the trial, that involved not just data collection but a practical intervention, was motivational and professionally satisfying for study nurses who were also practitioners and had faced the same challenges that the trial was trying to address.<br>When the trial stopped, it was missed by mothers and health workers; some health workers were worried about at-risk infants no longer accessing care. Clinic nurses also missed the support and buzz of being part of a trial. |
| Nature and extent of supportive supervision, mentoring and peer support | Supportive supervision and on-the-job mentoring by the research team was highly appreciated by study nurses and in turn by clinic nurses who referred to their acting as role models to them. They were also impressed and incentivised by their work ethic and high commitment to the research.<br>Mentoring, supportive supervision and peer to peer support enabled care acceptability, service and data quality and helped spark and sustain staff motivation to deliver consistent quality care<br>Study nurses did not ‘police’ care but supported nurses to deliver care. All worked together to figure how best deliver to care in their circumstance. |
|  | Regular presence and accessibility of study nurses and in turn, the wider research ream and their responsiveness to listen to and address implementation concerns likely strengthened implementation.<br>Study nurses felt safe to share challenges and exchange ideas with research team from their own experiences on how they had resolved them or not. Relationships and trust developed, with informal peer support and more personal social exchange nurtured in long car journeys to and from clinics.<br>Study nurses supported, to varying degrees, direct delivery of the intervention. This meant they experienced first-hand the challenges which facilitated learning by doing and enabled them to lead by example which clinic nurses appreciated. |
| Mothers provided health system resources | Mothers identified and referred cases for trial screening, advised mothers to attend follow up, to follow recommendations (including advocating the benefits of the muscle relaxation technique) and shared practical advice with each other. |
| Professional development interest and opportunities | The trial provided professional development opportunity missing from routine service provision and sparked ambition and drive for further self -improvement amongst the research team, clinic nurses and study nurses, some embarking on PhD studentships (two national, one international).<br>Professional development opportunities made possible through the trial (primary data collection, further secondary data analysis) were motivational for staff and extend beyond the trial period. However, individual ambitions were difficult to realise (identifying opportunities, making the connections, securing funding) and not possible for some. Study nurses and clinic nurses expressed keenness to pursue further professional improvement research but lacked information and agency to access the means of doing this, such as international research studentships. |

**S4 Table D:**
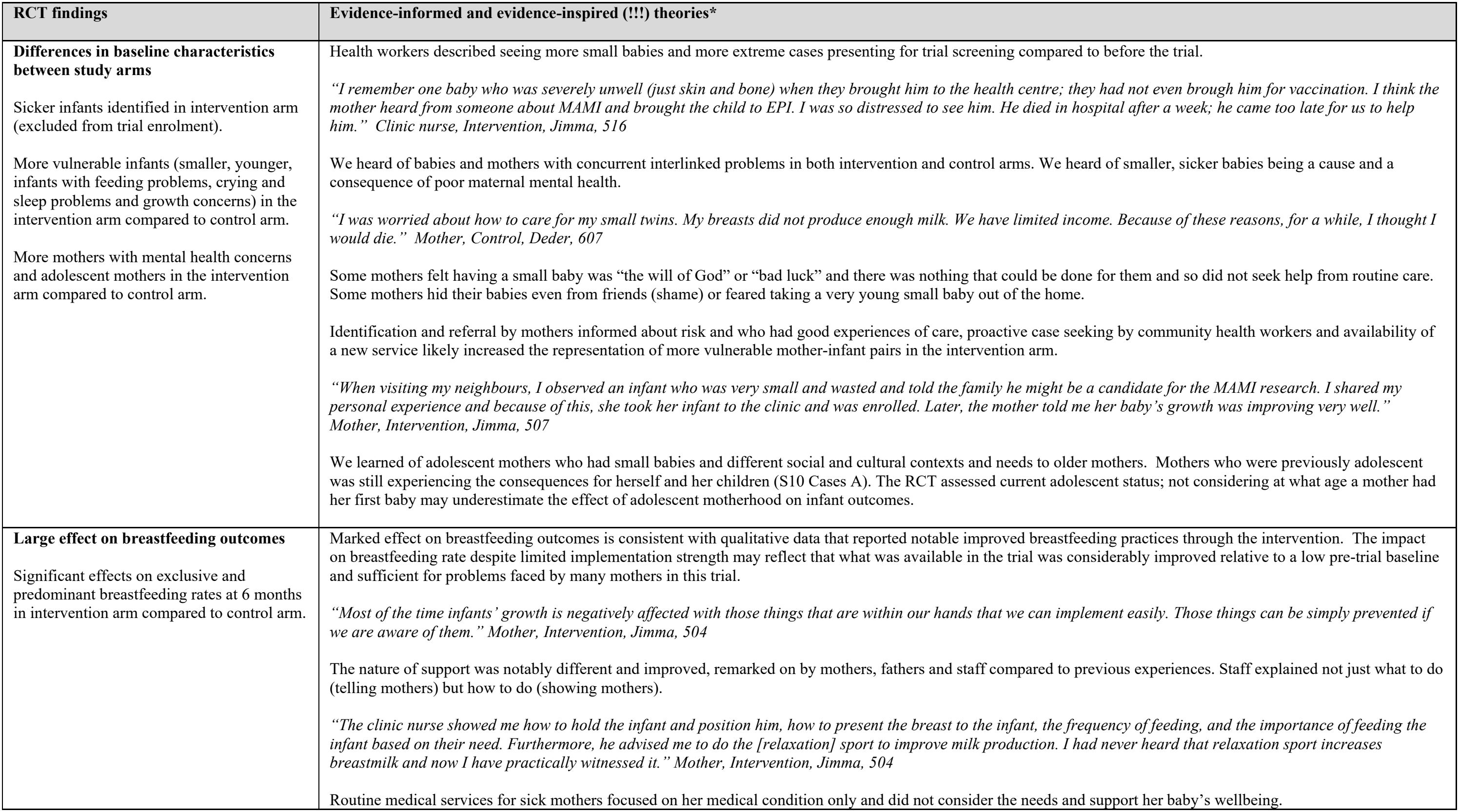
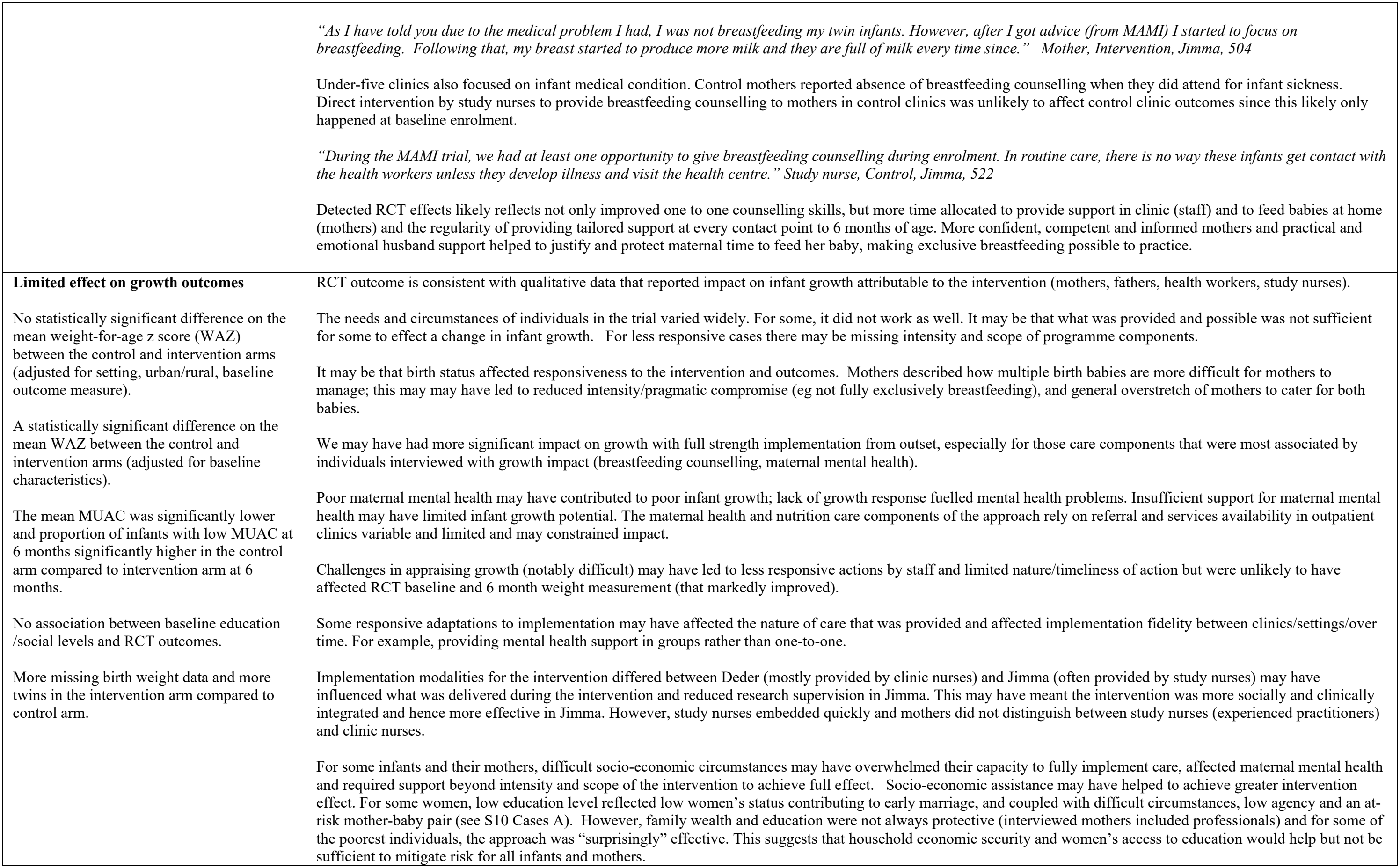
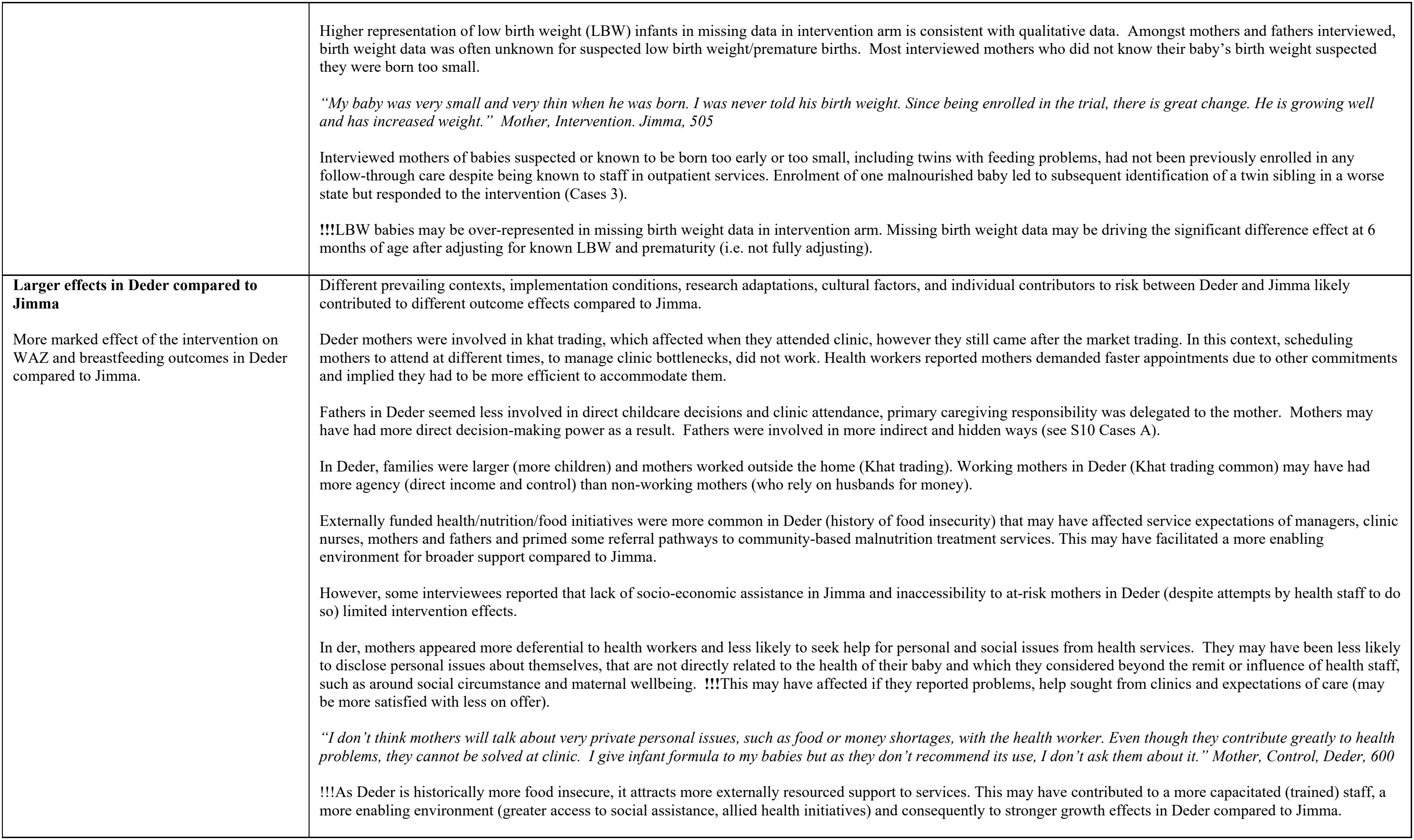
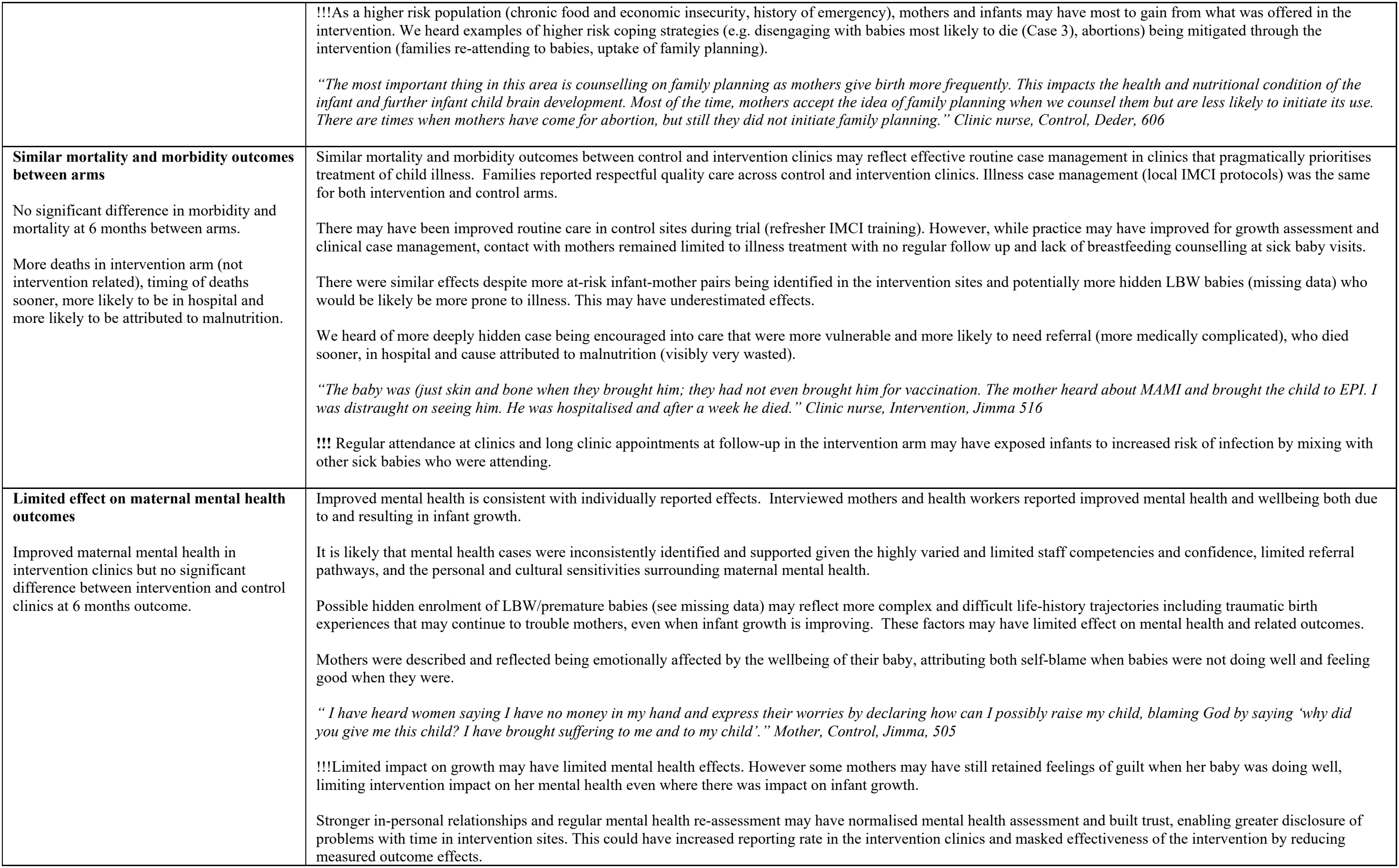
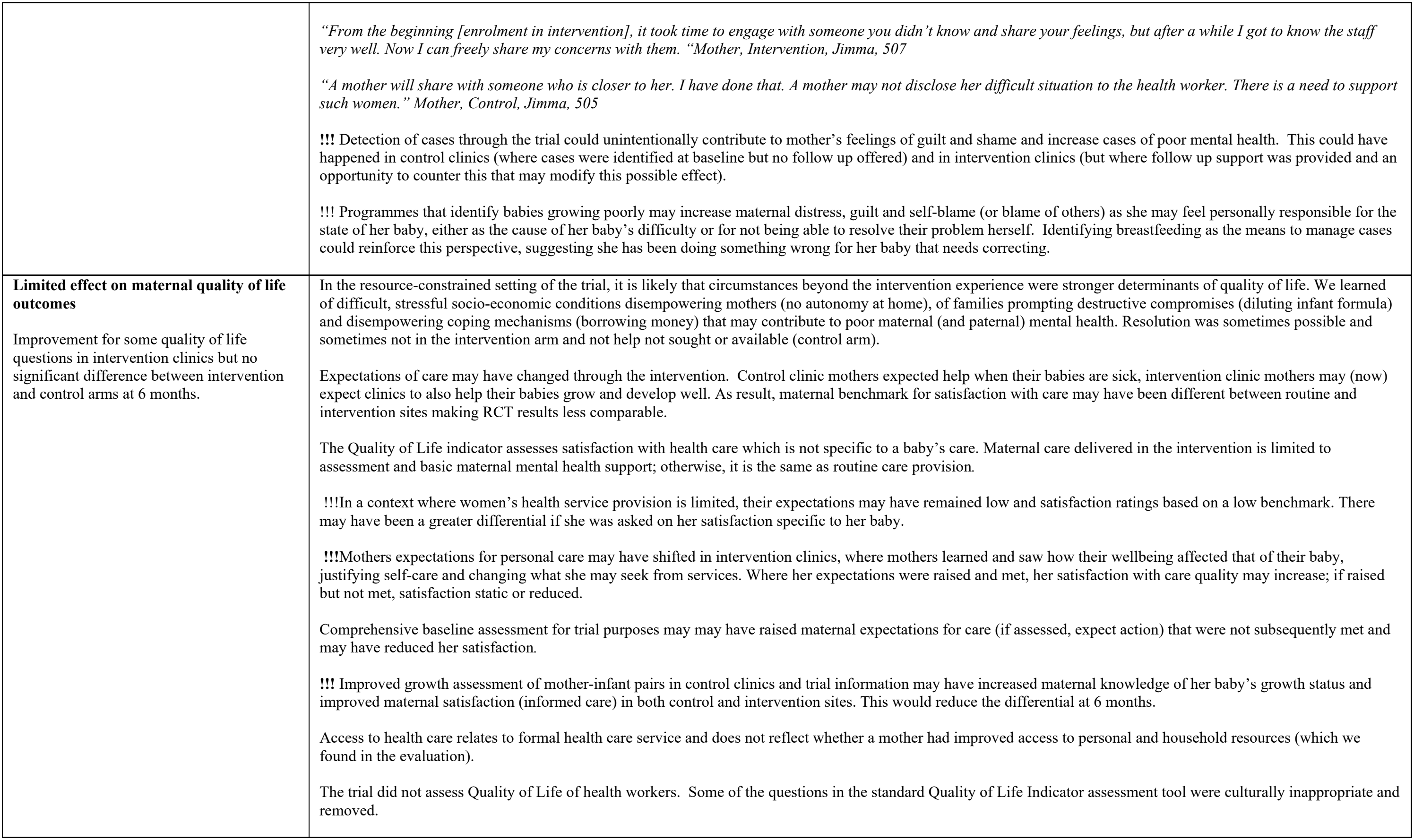
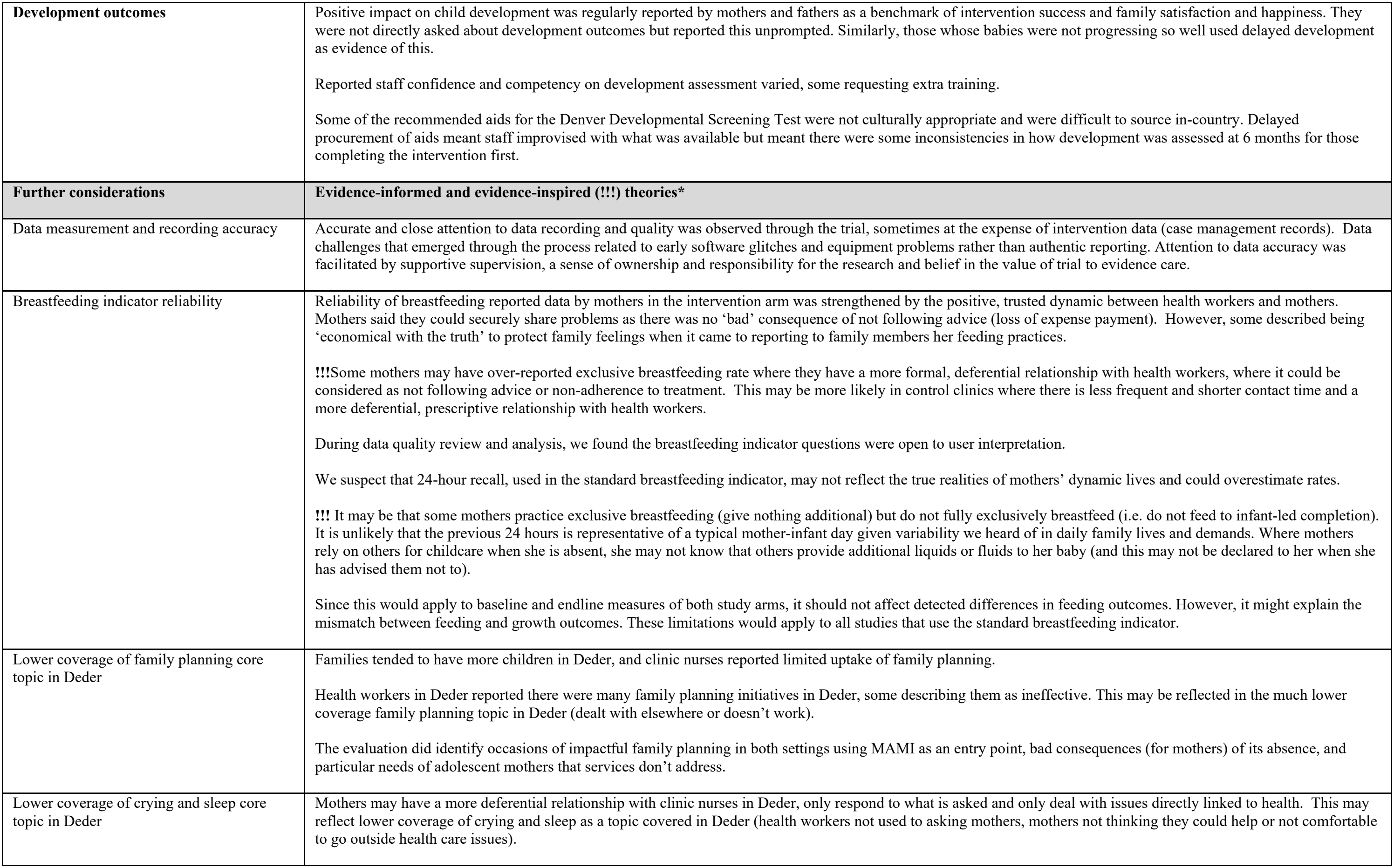
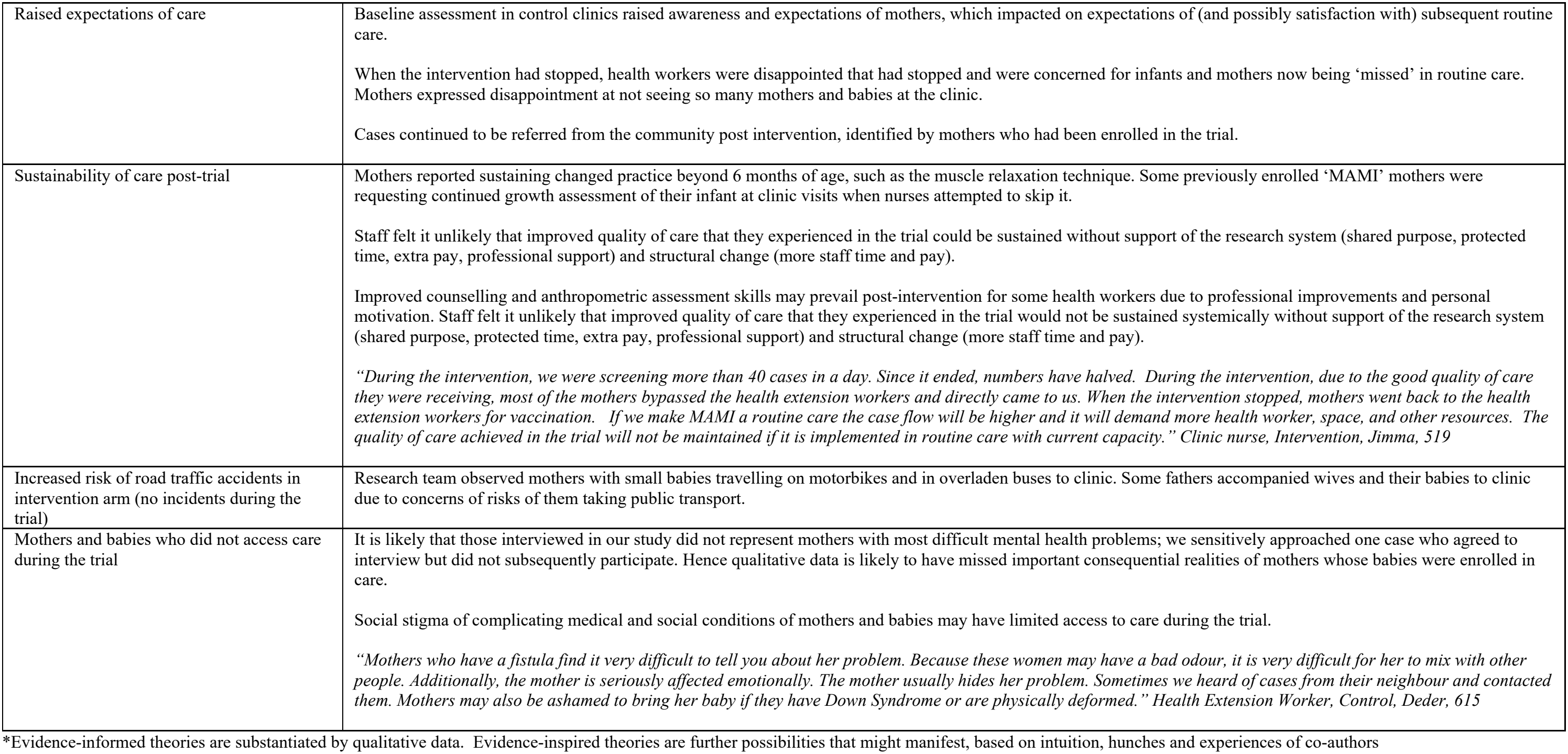
Rationale for explanations of RCT findings and further considerations.

| **RCT findings** | **Evidence-informed and evidence-inspired (!!!) theories\*** |
|---|---|
| **Differences in baseline characteristics between study arms**<br>Sicker infants identified in intervention arm (excluded from trial enrolment).<br>More vulnerable infants (smaller, younger, infants with feeding problems, crying and sleep problems and growth concerns) in the intervention arm compared to control arm.<br>More mothers with mental health concerns and adolescent mothers in the intervention arm compared to control arm. | Health workers described seeing more small babies and more extreme cases presenting for trial screening compared to before the trial.<br>*“I remember one baby who was severely unwell (just skin and bone) when they brought him to the health centre; they had not even brough him for vaccination. I think the mother heard from someone about MAMI and brought the child to EPI. I was so distressed to see him. He died in hospital after a week; he came too late for us to help him.” Clinic nurse, Intervention, Jimma, 516*<br>We heard of babies and mothers with concurrent interlinked problems in both intervention and control arms. We heard of smaller, sicker babies being a cause and a consequence of poor maternal mental health.<br>*“I was worried about how to care for my small twins. My breasts did not produce enough milk. We have limited income. Because of these reasons, for a while, I thought I would die.” Mother, Control, Deder, 607*<br>Some mothers felt having a small baby was “the will of God” or “bad luck” and there was nothing that could be done for them and so did not seek help from routine care. Some mothers hid their babies even from friends (shame) or feared taking a very young small baby out of the home.<br>Identification and referral by mothers informed about risk and who had good experiences of care, proactive case seeking by community health workers and availability of a new service likely increased the representation of more vulnerable mother-infant pairs in the intervention arm.<br>*“When visiting my neighbours, I observed an infant who was very small and wasted and told the family he might be a candidate for the MAMI research. I shared my personal experience and because of this, she took her infant to the clinic and was enrolled. Later, the mother told me her baby’s growth was improving very well.” Mother, Intervention, Jimma, 507*<br>We learned of adolescent mothers who had small babies and different social and cultural contexts and needs to older mothers. Mothers who were previously adolescent was still experiencing the consequences for herself and her children (S10 Cases A). The RCT assessed current adolescent status; not considering at what age a mother had her first baby may underestimate the effect of adolescent motherhood on infant outcomes. |
| **Large effect on breastfeeding outcomes**<br>Significant effects on exclusive and predominant breastfeeding rates at 6 months in intervention arm compared to control arm. | Marked effect on breastfeeding outcomes is consistent with qualitative data that reported notable improved breastfeeding practices through the intervention. The impact on breastfeeding rate despite limited implementation strength may reflect that what was available in the trial was considerably improved relative to a low pre-trial baseline and sufficient for problems faced by many mothers in this trial.<br>*“Most of the time infants’ growth is negatively affected with those things that are within our hands that we can implement easily. Those things can be simply prevented if we are aware of them.” Mother, Intervention, Jimma, 504*<br>The nature of support was notably different and improved, remarked on by mothers, fathers and staff compared to previous experiences. Staff explained not just what to do (telling mothers) but how to do (showing mothers).<br>*“The clinic nurse showed me how to hold the infant and position him, how to present the breast to the infant, the frequency of feeding, and the importance of feeding the infant based on their need. Furthermore, he advised me to do the [relaxation] sport to improve milk production. I had never heard that relaxation sport increases breastmilk and now I have practically witnessed it.” Mother, Intervention, Jimma, 504*<br>Routine medical services for sick mothers focused on her medical condition only and did not consider the needs and support her baby’s wellbeing.<br>*“As I have told you due to the medical problem I had, I was not breastfeeding my twin infants. However, after I got advice (from MAMI) I started to focus on breastfeeding. Following that, my breast started to produce more milk and they are full of milk every time since.” Mother, Intervention, Jimma, 504*<br>Under-five clinics also focused on infant medical condition. Control mothers reported absence of breastfeeding counselling when they did attend for infant sickness. Direct intervention by study nurses to provide breastfeeding counselling to mothers in control clinics was unlikely to affect control clinic outcomes since this likely only happened at baseline enrolment.<br>*“During the MAMI trial, we had at least one opportunity to give breastfeeding counselling during enrolment. In routine care, there is no way these infants get contact with the health workers unless they develop illness and visit the health centre.” Study nurse, Control, Jimma, 522*<br>Detected RCT effects likely reflects not only improved one to one counselling skills, but more time allocated to provide support in clinic (staff) and to feed babies at home (mothers) and the regularity of providing tailored support at every contact point to 6 months of age. More confident, competent and informed mothers and practical and emotional husband support helped to justify and protect maternal time to feed her baby, making exclusive breastfeeding possible to practice. |
| **Limited effect on growth outcomes**<br>No statistically significant difference on the mean weight-for-age z score (WAZ) between the control and intervention arms (adjusted for setting, urban/rural, baseline outcome measure).<br>A statistically significant difference on the mean WAZ between the control and intervention arms (adjusted for baseline characteristics).<br>The mean MUAC was significantly lower and proportion of infants with low MUAC at 6 months significantly higher in the control arm compared to intervention arm at 6 months.<br>No association between baseline education /social levels and RCT outcomes.<br>More missing birth weight data and more twins in the intervention arm compared to control arm. | RCT outcome is consistent with qualitative data that reported impact on infant growth attributable to the intervention (mothers, fathers, health workers, study nurses).<br>The needs and circumstances of individuals in the trial varied widely. For some, it did not work as well. It may be that what was provided and possible was not sufficient for some to effect a change in infant growth. For less responsive cases there may be missing intensity and scope of programme components.<br>It may be that birth status affected responsiveness to the intervention and outcomes. Mothers described how multiple birth babies are more difficult for mothers to manage; this may may have led to reduced intensity/pragmatic compromise (eg not fully exclusively breastfeeding), and general overstretch of mothers to cater for both babies.<br>We may have had more significant impact on growth with full strength implementation from outset, especially for those care components that were most associated by individuals interviewed with growth impact (breastfeeding counselling, maternal mental health).<br>Poor maternal mental health may have contributed to poor infant growth; lack of growth response fuelled mental health problems. Insufficient support for maternal mental health may have limited infant growth potential. The maternal health and nutrition care components of the approach rely on referral and services availability in outpatient clinics variable and limited and may constrained impact.<br>Challenges in appraising growth (notably difficult) may have led to less responsive actions by staff and limited nature/timeliness of action but were unlikely to have affected RCT baseline and 6 month weight measurement (that markedly improved).<br>Some responsive adaptations to implementation may have affected the nature of care that was provided and affected implementation fidelity between clinics/settings/over time. For example, providing mental health support in groups rather than one-to-one.<br>Implementation modalities for the intervention differed between Deder (mostly provided by clinic nurses) and Jimma (often provided by study nurses) may have influenced what was delivered during the intervention and reduced research supervision in Jimma. This may have meant the intervention was more socially and clinically integrated and hence more effective in Jimma. However, study nurses embedded quickly and mothers did not distinguish between study nurses (experienced practitioners) and clinic nurses.<br>For some infants and their mothers, difficult socio-economic circumstances may have overwhelmed their capacity to fully implement care, affected maternal mental health and required support beyond intensity and scope of the intervention to achieve full effect. Socio-economic assistance may have helped to achieve greater intervention effect. For some women, low education level reflected low women’s status contributing to early marriage, and coupled with difficult circumstances, low agency and an at-risk mother-baby pair (see S10 Cases A). However, family wealth and education were not always protective (interviewed mothers included professionals) and for some of the poorest individuals, the approach was “surprisingly” effective. This suggests that household economic security and women’s access to education would help but not be sufficient to mitigate risk for all infants and mothers.<br>Higher representation of low birth weight (LBW) infants in missing data in intervention arm is consistent with qualitative data. Amongst mothers and fathers interviewed, birth weight data was often unknown for suspected low birth weight/premature births. Most interviewed mothers who did not know their baby’s birth weight suspected they were born too small.<br>*“My baby was very small and very thin when he was born. I was never told his birth weight. Since being enrolled in the trial, there is great change. He is growing well and has increased weight.” Mother, Intervention. Jimma, 505*<br>Interviewed mothers of babies suspected or known to be born too early or too small, including twins with feeding problems, had not been previously enrolled in any follow-through care despite being known to staff in outpatient services. Enrolment of one malnourished baby led to subsequent identification of a twin sibling in a worse state but responded to the intervention (Cases 3).<br>**!!!**LBW babies may be over-represented in missing birth weight data in intervention arm. Missing birth weight data may be driving the significant difference effect at 6 months of age after adjusting for known LBW and prematurity (i.e. not fully adjusting). |
| **Larger effects in Deder compared to Jimma**<br>More marked effect of the intervention on WAZ and breastfeeding outcomes in Deder compared to Jimma. | Different prevailing contexts, implementation conditions, research adaptations, cultural factors, and individual contributors to risk between Deder and Jimma likely contributed to different outcome effects compared to Jimma.<br>Deder mothers were involved in khat trading, which affected when they attended clinic, however they still came after the market trading. In this context, scheduling mothers to attend at different times, to manage clinic bottlenecks, did not work. Health workers reported mothers demanded faster appointments due to other commitments and implied they had to be more efficient to accommodate them.<br>Fathers in Deder seemed less involved in direct childcare decisions and clinic attendance, primary caregiving responsibility was delegated to the mother. Mothers may have had more direct decision-making power as a result. Fathers were involved in more indirect and hidden ways (see S10 Cases A).<br>In Deder, families were larger (more children) and mothers worked outside the home (Khat trading). Working mothers in Deder (Khat trading common) may have had more agency (direct income and control) than non-working mothers (who rely on husbands for money).<br>Externally funded health/nutrition/food initiatives were more common in Deder (history of food insecurity) that may have affected service expectations of managers, clinic nurses, mothers and fathers and primed some referral pathways to community-based malnutrition treatment services. This may have facilitated a more enabling environment for broader support compared to Jimma.<br>However, some interviewees reported that lack of socio-economic assistance in Jimma and inaccessibility to at-risk mothers in Deder (despite attempts by health staff to do so) limited intervention effects.<br>In der, mothers appeared more deferential to health workers and less likely to seek help for personal and social issues from health services. They may have been less likely to disclose personal issues about themselves, that are not directly related to the health of their baby and which they considered beyond the remit or influence of health staff, such as around social circumstance and maternal wellbeing. **!!!**This may have affected if they reported problems, help sought from clinics and expectations of care (may be more satisfied with less on offer).<br>*“I don’t think mothers will talk about very private personal issues, such as food or money shortages, with the health worker. Even though they contribute greatly to health problems, they cannot be solved at clinic. I give infant formula to my babies but as they don’t recommend its use, I don’t ask them about it.” Mother, Control, Deder, 600*<br>!!!As Deder is historically more food insecure, it attracts more externally resourced support to services. This may have contributed to a more capacitated (trained) staff, a more enabling environment (greater access to social assistance, allied health initiatives) and consequently to stronger growth effects in Deder compared to Jimma.<br>!!!As a higher risk population (chronic food and economic insecurity, history of emergency), mothers and infants may have most to gain from what was offered in the intervention. We heard examples of higher risk coping strategies (e.g. disengaging with babies most likely to die (Case 3), abortions) being mitigated through the intervention (families re-attending to babies, uptake of family planning).<br>*“The most important thing in this area is counselling on family planning as mothers give birth more frequently. This impacts the health and nutritional condition of the infant and further infant child brain development. Most of the time, mothers accept the idea of family planning when we counsel them but are less likely to initiate its use. There are times when mothers have come for abortion, but still they did not initiate family planning.” Clinic nurse, Control, Deder, 606* |
| **Similar mortality and morbidity outcomes between arms**<br>No significant difference in morbidity and mortality at 6 months between arms.<br>More deaths in intervention arm (not intervention related), timing of deaths sooner, more likely to be in hospital and more likely to be attributed to malnutrition. | Similar mortality and morbidity outcomes between control and intervention clinics may reflect effective routine case management in clinics that pragmatically prioritises treatment of child illness. Families reported respectful quality care across control and intervention clinics. Illness case management (local IMCI protocols) was the same for both intervention and control arms.<br>There may have been improved routine care in control sites during trial (refresher IMCI training). However, while practice may have improved for growth assessment and clinical case management, contact with mothers remained limited to illness treatment with no regular follow up and lack of breastfeeding counselling at sick baby visits.<br>There were similar effects despite more at-risk infant-mother pairs being identified in the intervention sites and potentially more hidden LBW babies (missing data) who would be likely be more prone to illness. This may have underestimated effects.<br>We heard of more deeply hidden case being encouraged into care that were more vulnerable and more likely to need referral (more medically complicated), who died sooner, in hospital and cause attributed to malnutrition (visibly very wasted).<br>*“The baby was (just skin and bone when they brought him; they had not even brought him for vaccination. The mother heard about MAMI and brought the child to EPI. I was distraught on seeing him. He was hospitalised and after a week he died.” Clinic nurse, Intervention, Jimma 516*<br>**!!!** Regular attendance at clinics and long clinic appointments at follow-up in the intervention arm may have exposed infants to increased risk of infection by mixing with other sick babies who were attending. |
| **Limited effect on maternal mental health outcomes**<br>Improved maternal mental health in intervention clinics but no significant difference between intervention and control clinics at 6 months outcome. | Improved mental health is consistent with individually reported effects. Interviewed mothers and health workers reported improved mental health and wellbeing both due to and resulting in infant growth.<br>It is likely that mental health cases were inconsistently identified and supported given the highly varied and limited staff competencies and confidence, limited referral pathways, and the personal and cultural sensitivities surrounding maternal mental health.<br>Possible hidden enrolment of LBW/premature babies (see missing data) may reflect more complex and difficult life-history trajectories including traumatic birth experiences that may continue to trouble mothers, even when infant growth is improving. These factors may have limited effect on mental health and related outcomes.<br>Mothers were described and reflected being emotionally affected by the wellbeing of their baby, attributing both self-blame when babies were not doing well and feeling good when they were.<br>*“ I have heard women saying I have no money in my hand and express their worries by declaring how can I possibly raise my child, blaming God by saying ‘why did you give me this child? I have brought suffering to me and to my child’.” Mother, Control, Jimma, 505*<br>!!!Limited impact on growth may have limited mental health effects. However some mothers may have still retained feelings of guilt when her baby was doing well, limiting intervention impact on her mental health even where there was impact on infant growth.<br>Stronger in-personal relationships and regular mental health re-assessment may have normalised mental health assessment and built trust, enabling greater disclosure of problems with time in intervention sites. This could have increased reporting rate in the intervention clinics and masked effectiveness of the intervention by reducing measured outcome effects.<br>*“From the beginning [enrolment in intervention], it took time to engage with someone you didn’t know and share your feelings, but after a while I got to know the staff very well. Now I can freely share my concerns with them. “Mother, Intervention, Jimma, 507*<br>*“A mother will share with someone who is closer to her. I have done that. A mother may not disclose her difficult situation to the health worker. There is a need to support such women.” Mother, Control, Jimma, 505*<br>**!!!** Detection of cases through the trial could unintentionally contribute to mother’s feelings of guilt and shame and increase cases of poor mental health. This could have happened in control clinics (where cases were identified at baseline but no follow up offered) and in intervention clinics (but where follow up support was provided and an opportunity to counter this that may modify this possible effect).<br>!!! Programmes that identify babies growing poorly may increase maternal distress, guilt and self-blame (or blame of others) as she may feel personally responsible for the state of her baby, either as the cause of her baby’s difficulty or for not being able to resolve their problem herself. Identifying breastfeeding as the means to manage cases could reinforce this perspective, suggesting she has been doing something wrong for her baby that needs correcting. |
| **Limited effect on maternal quality of life outcomes**<br>Improvement for some quality of life questions in intervention clinics but no significant difference between intervention and control arms at 6 months. | In the resource-constrained setting of the trial, it is likely that circumstances beyond the intervention experience were stronger determinants of quality of life. We learned of difficult, stressful socio-economic conditions disempowering mothers (no autonomy at home), of families prompting destructive compromises (diluting infant formula) and disempowering coping mechanisms (borrowing money) that may contribute to poor maternal (and paternal) mental health. Resolution was sometimes possible and sometimes not in the intervention arm and not help not sought or available (control arm).<br>Expectations of care may have changed through the intervention. Control clinic mothers expected help when their babies are sick, intervention clinic mothers may (now) expect clinics to also help their babies grow and develop well. As result, maternal benchmark for satisfaction with care may have been different between routine and intervention sites making RCT results less comparable.<br>The Quality of Life indicator assesses satisfaction with health care which is not specific to a baby’s care. Maternal care delivered in the intervention is limited to assessment and basic maternal mental health support; otherwise, it is the same as routine care provision.<br>!!!In a context where women’s health service provision is limited, their expectations may have remained low and satisfaction ratings based on a low benchmark. There may have been a greater differential if she was asked on her satisfaction specific to her baby.<br>**!!!**Mothers expectations for personal care may have shifted in intervention clinics, where mothers learned and saw how their wellbeing affected that of their baby, justifying self-care and changing what she may seek from services. Where her expectations were raised and met, her satisfaction with care quality may increase; if raised but not met, satisfaction static or reduced.<br>Comprehensive baseline assessment for trial purposes may may have raised maternal expectations for care (if assessed, expect action) that were not subsequently met and may have reduced her satisfaction.<br>**!!!** Improved growth assessment of mother-infant pairs in control clinics and trial information may have increased maternal knowledge of her baby’s growth status and improved maternal satisfaction (informed care) in both control and intervention sites. This would reduce the differential at 6 months.<br>Access to health care relates to formal health care service and does not reflect whether a mother had improved access to personal and household resources (which we found in the evaluation).<br>The trial did not assess Quality of Life of health workers. Some of the questions in the standard Quality of Life Indicator assessment tool were culturally inappropriate and removed. |
| **Development outcomes** | Positive impact on child development was regularly reported by mothers and fathers as a benchmark of intervention success and family satisfaction and happiness. They were not directly asked about development outcomes but reported this unprompted. Similarly, those whose babies were not progressing so well used delayed development as evidence of this.<br>Reported staff confidence and competency on development assessment varied, some requesting extra training.<br>Some of the recommended aids for the Denver Developmental Screening Test were not culturally appropriate and were difficult to source in-country. Delayed procurement of aids meant staff improvised with what was available but meant there were some inconsistencies in how development was assessed at 6 months for those completing the intervention first. |
| **Further considerations** | **Evidence-informed and evidence-inspired (!!!) theories\*** |
| Data measurement and recording accuracy | Accurate and close attention to data recording and quality was observed through the trial, sometimes at the expense of intervention data (case management records). Data challenges that emerged through the process related to early software glitches and equipment problems rather than authentic reporting. Attention to data accuracy was facilitated by supportive supervision, a sense of ownership and responsibility for the research and belief in the value of trial to evidence care. |
| Breastfeeding indicator reliability | Reliability of breastfeeding reported data by mothers in the intervention arm was strengthened by the positive, trusted dynamic between health workers and mothers. Mothers said they could securely share problems as there was no ‘bad’ consequence of not following advice (loss of expense payment). However, some described being ‘economical with the truth’ to protect family feelings when it came to reporting to family members her feeding practices.<br>**!!!**Some mothers may have over-reported exclusive breastfeeding rate where they have a more formal, deferential relationship with health workers, where it could be considered as not following advice or non-adherence to treatment. This may be more likely in control clinics where there is less frequent and shorter contact time and a more deferential, prescriptive relationship with health workers.<br>During data quality review and analysis, we found the breastfeeding indicator questions were open to user interpretation.<br>We suspect that 24-hour recall, used in the standard breastfeeding indicator, may not reflect the true realities of mothers’ dynamic lives and could overestimate rates.<br>**!!!** It may be that some mothers practice exclusive breastfeeding (give nothing additional) but do not fully exclusively breastfeed (i.e. do not feed to infant-led completion). It is unlikely that the previous 24 hours is representative of a typical mother-infant day given variability we heard of in daily family lives and demands. Where mothers rely on others for childcare when she is absent, she may not know that others provide additional liquids or fluids to her baby (and this may not be declared to her when she has advised them not to).<br>Since this would apply to baseline and endline measures of both study arms, it should not affect detected differences in feeding outcomes. However, it might explain the mismatch between feeding and growth outcomes. These limitations would apply to all studies that use the standard breastfeeding indicator. |
| Lower coverage of family planning core topic in Deder | Families tended to have more children in Deder, and clinic nurses reported limited uptake of family planning.<br>Health workers in Deder reported there were many family planning initiatives in Deder, some describing them as ineffective. This may be reflected in the much lower coverage family planning topic in Deder (dealt with elsewhere or doesn’t work).<br>The evaluation did identify occasions of impactful family planning in both settings using MAMI as an entry point, bad consequences (for mothers) of its absence, and particular needs of adolescent mothers that services don’t address. |
| Lower coverage of crying and sleep core topic in Deder | Mothers may have a more deferential relationship with clinic nurses in Deder, only respond to what is asked and only deal with issues directly linked to health. This may reflect lower coverage of crying and sleep as a topic covered in Deder (health workers not used to asking mothers, mothers not thinking they could help or not comfortable to go outside health care issues). |
| Raised expectations of care | Baseline assessment in control clinics raised awareness and expectations of mothers, which impacted on expectations of (and possibly satisfaction with) subsequent routine care.<br>When the intervention had stopped, health workers were disappointed that had stopped and were concerned for infants and mothers now being ‘missed’ in routine care. Mothers expressed disappointment at not seeing so many mothers and babies at the clinic.<br>Cases continued to be referred from the community post intervention, identified by mothers who had been enrolled in the trial. |
| Sustainability of care post-trial | Mothers reported sustaining changed practice beyond 6 months of age, such as the muscle relaxation technique. Some previously enrolled ‘MAMI’ mothers were requesting continued growth assessment of their infant at clinic visits when nurses attempted to skip it.<br>Staff felt it unlikely that improved quality of care that they experienced in the trial could be sustained without support of the research system (shared purpose, protected time, extra pay, professional support) and structural change (more staff time and pay).<br>Improved counselling and anthropometric assessment skills may prevail post-intervention for some health workers due to professional improvements and personal motivation. Staff felt it unlikely that improved quality of care that they experienced in the trial would not be sustained systemically without support of the research system (shared purpose, protected time, extra pay, professional support) and structural change (more staff time and pay).<br>*“During the intervention, we were screening more than 40 cases in a day. Since it ended, numbers have halved. During the intervention, due to the good quality of care they were receiving, most of the mothers bypassed the health extension workers and directly came to us. When the intervention stopped, mothers went back to the health extension workers for vaccination. If we make MAMI a routine care the case flow will be higher and it will demand more health worker, space, and other resources. The quality of care achieved in the trial will not be maintained if it is implemented in routine care with current capacity.” Clinic nurse, Intervention, Jimma, 519* |
| Increased risk of road traffic accidents in intervention arm (no incidents during the trial) | Research team observed mothers with small babies travelling on motorbikes and in overladen buses to clinic. Some fathers accompanied wives and their babies to clinic due to concerns of risks of them taking public transport. |
| Mothers and babies who did not access care during the trial | It is likely that those interviewed in our study did not represent mothers with most difficult mental health problems; we sensitively approached one case who agreed to interview but did not subsequently participate. Hence qualitative data is likely to have missed important consequential realities of mothers whose babies were enrolled in care.<br>Social stigma of complicating medical and social conditions of mothers and babies may have limited access to care during the trial.<br>*“Mothers who have a fistula find it very difficult to tell you about her problem. Because these women may have a bad odour, it is very difficult for her to mix with other people. Additionally, the mother is seriously affected emotionally. The mother usually hides her problem. Sometimes we heard of cases from their neighbour and contacted them. Mothers may also be ashamed to bring her baby if they have Down Syndrome or are physically deformed.” Health Extension Worker, Control, Deder, 615* |

\*Evidence-informed theories are substantiated by qualitative data.  Evidence-inspired theories are further possibilities that might manifest, based on intuition, hunches and experiences of co-authors

**S5 Fig A:**
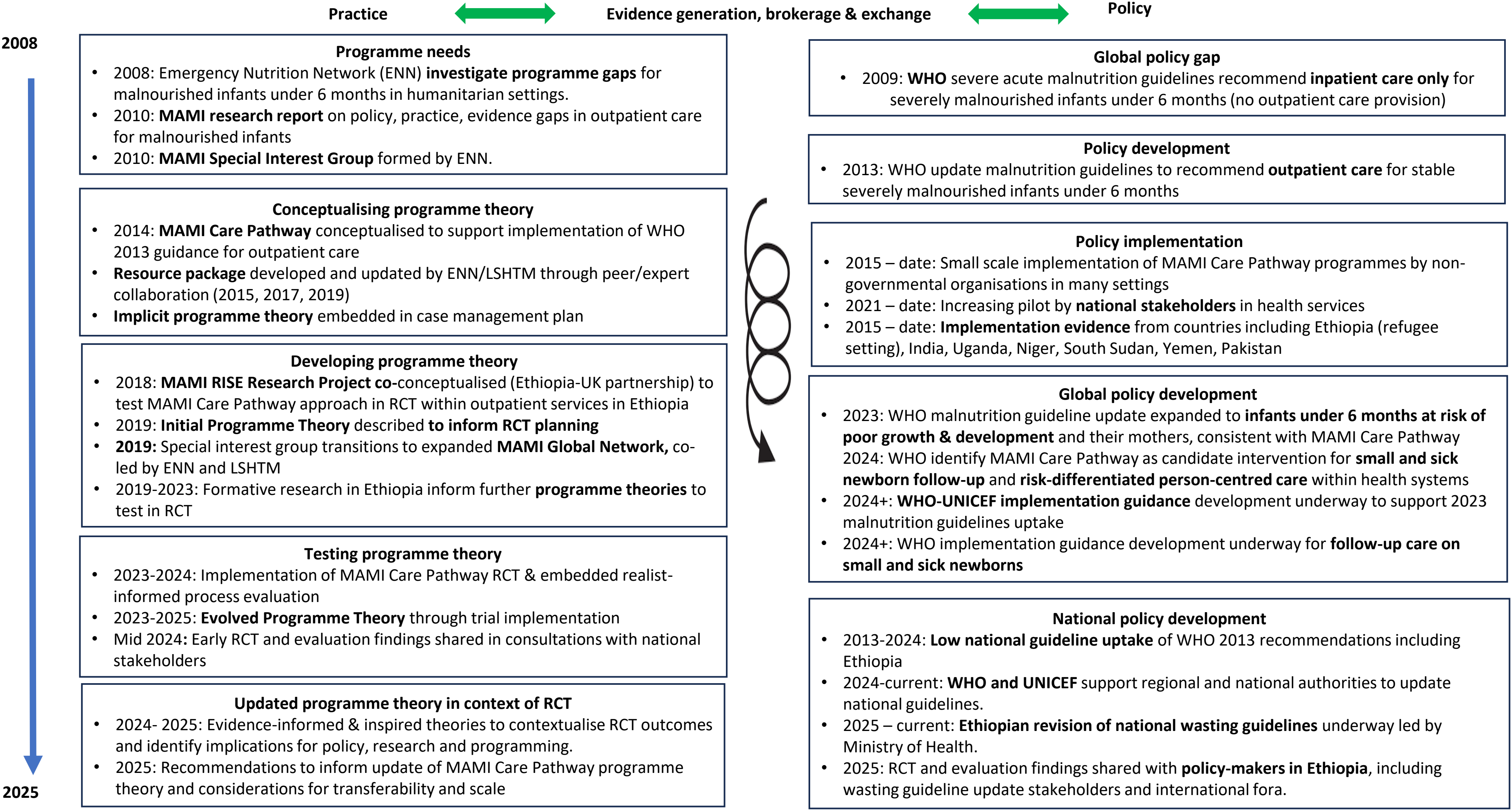
Evolution of MAMI Care Pathway Programme Theory in the context of evidencing policy & practice.

## S6 Content A: Optimistic and pessimistic programme theories

### Optimistic theories

#### Mother centred

- If we look for problems early, such as when a baby comes for vaccination, and ask mothers to keep coming for clinic visits until their baby is 6 months of age, then then we can find at risk babies and provide care quicker before a problem become more serious.
- If we provide care for babies and their mothers in the community, then they are more likely to come, as it is easier and less expensive than inpatient care.
- If we provide individual breastfeeding counselling to a mother, then exclusive breastfeeding is possible for her because we have helped her to overcome her own difficulties.
- If we help a mother’s mental health, then she will be more able to care for her baby, as this will help her cope with difficulties she may have.
- If we provide a mother with advice on her baby’s crying and sleep, then she will know when to be concerned or not, because she understands what is normal for young babies.
- If we involve fathers and other family members in the care of babies, then they will help a mother to follow advice and attend clinic, because they understand what is needed and why it is important for the mother and baby.
- What else do you think we need to know, to really understand how care could work better for mothers and babies like you?

#### Health worker centred

- If we provide care checklist and guides, then staff will provide more consistent care, *because they are prompted and reminded on all components and how to deal with them*.
- If we target at-risk infant-mother pairs, then this will improve system efficiencies *because this will help prioritise limited health system resources to those who are most likely to benefit from support*.
- If we embed and build on IMCI as part of MAMI Care, then this is more efficient for health services and will help strengthen its implementation *because it will reinvigorate attention and elevate its importance in child growth and development*.
- If we target babies not growing well, not just those who are sick, then they will recover quicker and at less cost to families and health services and will be at lower risk of malnutrition, poor growth and development, *because they will access care earlier when problems are less complicated and can be managed in outpatient care*.
- If we include maternal mental wellbeing as part of assessment and support, then staff are more confident to ask about mental health *because they are provided with practical actions on how to handle sensitive or difficult issues that emerge*.
- If we provide advice about crying and sleep, then we will help prevent feeding/health problems *because we will counter or prevent inappropriate feeding or health practices*.
- If we provide follow up to 6 months of age, then problems will be identified earlier, *because mothers and babies are being monitored and are engaged in the health system*.
- If we involve fathers in care, then mothers will be able to implement advice *because they have more emotional and practical support for childcare*.
- If we provide care at outpatient centres, then mothers more likely to attend *because there is less financial and opportunity cost than inpatient care*.
- If we de-escalate follow up (reduce frequency of visits) when babies are improving, then mothers are more likely to continue to attend *because there is less demand on their time*.

### Pessimistic theories

#### Mother centred

- MAMI care does not provide something physical (like therapeutic food) and so less incentive for mothers to attend.
- Mothers have limited time to attend clinic and stay for counselling and are less likely to keep attending for follow up when baby doesn’t look sick.
- High staff turnover/task sharing means mothers don’t see the same health worker consistently and so don’t establish close relationship/rapport and less trust in advice.
- Under five clinic staff not comfortable or skilled to assess maternal mental and physical health, especially when there is no private area.
- Mothers may not be comfortable to discuss mental health issues where there is a lack of privacy and they don’t know the staff well enough.
- Mothers with difficult socio-economic circumstances, with domestic or external work commitments, and lacking family support or needing to support other family members, cannot prioritise their own well-being (food, health), and cannot practice advice from clinic.
- Not being able to implement advice increases stress and guilt of mothers dissuading them from attending or leading them to report what they should be doing rather than what they are.
- Providing financial compensation to attend clinic appointments as part of the research trial incentivises attendance – in real-life services, without this, there is too much opportunity cost and mothers won’t attend for preventive care, only if a baby is sick.

#### Health worker centred

- The MAMI Care Pathway approach relies heavily on IMCI which is inconsistently implemented in health clinics. Limitations with existing services may limit effects.
- The approach may be seen just as a rebranding of IMCI, nothing different, that may affect staff interest and uptake.
- MAMI Care Pathway Checklists may become a tick box exercise.
- Comprehensive care may be considered as complicated care that is too for outpatient clinics.
- Staff are already at full or over capacity, affecting staff cover for intervention, gaps in services or short cuts on what is provided/quality of care.
- MAMI Care Pathway future or wider potential to reduce time and costs, such as for inpatient care, is insufficient to compensate for immediate increased time and cost for outpatient care.
- Staff do not have the skills to do breastfeeding counselling support for at risk infants.
- Staff do not have the time to do breastfeeding counselling support.
- Inadequate space to allow for more privacy limits support to mothers on sensitive issues.
- Lack of medication supplies at clinics requiring mothers to buy prescriptions may reduce treatment strength and add to family burden and stress.
- New staff won’t have established relationships with mothers that may affect disclosure of more sensitive issues.
- There is no direct maternal health and nutrition support in the MAMI Care Pathway approach, relying on existing services and referrals. This may be insufficient in practice and limit acceptability and effectiveness.
- Lack of specialist mental health services for referral of higher risk cases may dissuade staff from assessing mothers.

## S7 Checklist: Inclusivity in Global Health Research

### Inclusivity in global research

PLOS’ policy on inclusivity in global research aims to improve transparency in the reporting of research performed outside of researchers’ own country or community and ensures that PLOS publications reporting global research adhere to high standards for research ethics and authorship. Authors of relevant research articles may be asked to complete the questionnaire below, which outlines ethical, cultural, and scientific considerations specific to inclusivity in global research. This questionnaire may be requested when researchers have travelled to a different country to conduct research, if research uses samples collected in another country, research with Indigenous populations or their lands, or if research is on cultural artefacts. Researchers travelling to another country solely to use laboratory equipment will not normally be required to complete the questionnaire. However, the questionnaire can be requested at the journal’s discretion for any submission – if you have been requested to complete this questionnaire by the PLOS journal you submitted to, please do so.

Please complete the questionnaire below and include this as a Supporting Information file with your manuscript. Note that if your paper is accepted for publication, this checklist will be published with your article in the supporting information files. Please ensure that you reference the checklist in the main body of your manuscript. We suggest adding a subsection ‘Inclusivity in global research’ to your Methods section and adding the following sentence: “Additional information regarding the ethical, cultural, and scientific considerations specific to inclusivity in global research is included in the Supporting Information (SX Checklist)”

The questions have been designed to be applicable to a wide range of study types, and there are subsections for both human subjects research and non-human subjects research. If any of the questions are not relevant to your research please mark them as “N/A” as appropriate.

#### Ethical considerations, permits and authorship

##### This section is applicable to all research types

Provide details as to who granted permissions and/or consent for the study to take place in the Methods section of your manuscript. This should include the names of all ethics boards, governmental organizations, community leaders or other bodies that provided approval for the study. If individuals provided approval refer to these people by their role or title but do not list their name(s).

Institutional and ethical approvals were obtained for the broader MAMI RISE Research Project (2019–2025) and this embedded process evaluation. The study received ethical approval from the Jimma University Institutional Review Board (IRB) (JUIH/IRB/285/23) and the LSHTM Research Ethics Committee (28206). Permissions from local authorities were also secured by local researchers from clinic and district managers in both locations. These details are reported in the Methods section (page 4).

If there were any deviations from the study protocol after approval was obtained please provide details of these changes in the Methods section of your manuscript.

No deviations from the approved study protocol occurred. Iterative refinement of data collection and analysis was consistent with the realist-informed study design. Reported on page number: 4

Did this study involve local collaborators that are residents of the country where the research was conducted or members of the community studied? If you do not have any authors from said communities, please provide an explanation for this below.

Yes, the study involved local researchers and collaborators based in Ethiopia. This process evaluation was embedded within a five-year co-creative partnership between Jimma University (Ethiopia), GOAL Ethiopia, the London School of Hygiene and Tropical Medicine (LSHTM, UK) and the Emergency Nutrition Network (ENN, UK). All local collaborators who met the authorship criteria are included in the author byline. Seven local and six international co-authors are named on the manuscript, with the local field researcher who conducted the primary data collection listed as second author. Local researchers co-led study conceptualisation, contextual design, primary data collection, data analysis and interpretation, and manuscript preparation. The first author led all aspects of the study as part of her doctoral research, and the last author was her primary PhD supervisor.

We engaged researchers employed by Jimma University and national staff of GOAL Ethiopia to draw on and invest in existing national human resources. Local co-authors were remunerated for their time on this study as part of the wider MAMI RISE Research Project.

All travel to clinics was facilitated using research-funded and maintained vehicles managed by Jimma University and GOAL Ethiopia. Recommended accommodation was arranged for the field researcher when working away from home (from Jimma to Deder), with full logistical support, including transfers. Staff were encouraged to take weekends off. Interview schedules were coordinated around staff members’ personal circumstances, including their usual place of residence and family commitments.

Everyone listed as an author should meet PLOS’ criteria for authorship and all individuals who meet these criteria should be included in the author byline, rather than the acknowledgements. For further information please see the journal’s Authorship Policy.

#### Human subjects research (e.g. health research, medical research, cross-cultural psychology)

Did you obtain written informed consent from a representative of the local community or region before the research took place? How did you establish who speaks for the community? Details of written informed consent obtained from study participants should be reported separately in the Methods section of your manuscript.

Written permission was obtained from Regional, Zonal, Woreda and clinic managers/ health center heads acting in their official capacities before data collection commenced, in addition to ethical approval from Jimma University. Separate community-level consent was not sought specifically for the process evaluation. Rather, community representatives and leaders were informed about the wider research project by local researchers through their established relationships and networks within the communities.

How did members of the local community provide input on the aims of the research investigation, its methodology, and its anticipated outcome(s)?

Implementation evidence was identified by Ethiopian policymakers during the pre-trial feasibility study as a prerequisite for interpreting the RCT findings and appraising the potential for integration and scale within the national health system. Local priorities and the research question were shaped by formative research (2019– 2024), including a 2019 national consultation and a 2023 pre-trial feasibility study that consulted local health workers and national stakeholders, including nine Ministry of Health representatives.

The design of the evaluation, including the initial programme theory, was informed by the pre-trial feasibility study to maximise alignment with national policy and local priorities and strengthen local relevance. Health workers were asked how they anticipated mothers would respond to the intervention, and their perspectives informed the initial programme theory and the design of interview questions. Direct consultation with mothers was not possible given the time and resource constraints of completing the feasibility study ahead of the trial, and this was acknowledged as a limitation of the feasibility study. Interview guides for the process evaluation were co-designed by international and local researchers, reviewed by setting-specific researchers and field-tested locally to ensure cultural appropriateness and sensitivity to local traditions and religious considerations.

The process evaluation involved interviews with mothers enrolled with their infants in the trial and with fathers whose wives and infants were enrolled, across both intervention and control clinics. This included exploring the burden and consequences of the research process and of care, including gaps in care, for mothers and families. Their experiences directly informed the evolution of the programme theory and will be shared in national and subnational consultations to examine the implications for person-centred care within routine health services.

Health workers are also members of the communities in which the research was conducted. Their lived experiences of delivering services under constrained circumstances, including the challenges they faced in addressing needs that existing services could not meet, shaped the analytical lens and researchers’ sensitivity to the data. This included attention to the wellbeing of health workers themselves.

When engaging with the local community, how did you ensure that the informed consent documents and other materials could be understood by local stakeholders?

Participant information sheets, informed consent forms and interview guides were translated into local languages (Amharic and Afaan Oromo) and field-tested locally to ensure clarity and cultural appropriateness.

Interviews were conducted by an experienced local researcher, a clinical nurse trained in mental health support and child development. Interviewees were identified by clinic nurses, study nurses and the field researcher. Before each interview, the field researcher provided participants with information sheets and explained the information verbally before obtaining informed consent. Participants were advised that they could decline to answer any sensitive questions or stop the interview at any time and were reassured that participation would not affect their healthcare or employment. Written informed consent was obtained and witnessed by the field researcher before each interview, with verbal consent available where required. Although verbal consent was available as an option, written informed consent was obtained from all participants and witnessed by the field researcher before each interview.

Will the findings of the research be made available in an understandable format to stakeholders in the community where the study was conducted (e.g. via a presentation, summary report, copies of publications, etc.)? Please provide details of how this will be achieved.

Preliminary findings from both the process evaluation and the RCT were shared and critically examined in national workshops co-led by local and international researchers in Addis Ababa, Dire Dawa and Jimma (July 2024). These discussions informed further analyses, the findings of which were shared in meetings with senior stakeholders, including Ministry of Health officials, in Addis Ababa (January 2025). Further dissemination involved local and international researchers participating together in international meetings in Paris (September 2024), Athens (February 2025) and Belgrade (October 2025).

Local researchers led the dissemination of research findings to participating communities and stakeholders through local meetings at participating clinics. Written and oral lay summaries were developed in local languages (Amharic and Afaan Oromo), as well as English. These were used were needed as determined by the local researchers for the particular context. The manuscript abstract will also be translated into Amharic and Afaan Oromo.

Findings from the MAMI RISE RCT were shared at a dissemination meeting in Deder Woreda health at the health centers that took part in the RCT. A total of 418 people participated directly, and more than 100 people who were at the clinics for other services participated indirectly. Attendees included kebele leaders, health extension workers, health professionals and study participants from the health facility catchment areas.

Qualitative data supporting the reported findings are presented within the manuscript, figures and supplementary materials, including case studies and interview excerpts (quotations). Unrestricted public access to the full qualitative dataset is not provided due to the sensitive nature of the data and the need to safeguard participant confidentiality and anonymity. Requests for access to additional qualitative data may be directed to the first author (MM), subject to appropriate ethical and confidentiality safeguards.

#### Non-human subjects research using specimens/ animals collected as part of the study, or those housed in archival collections. Examples include archaeology, paleontology, botany and zoology

Did the permission you obtained from a local authority to perform the study include an agreement on access to outputs and benefit sharing? This may include procedures to enable fair distribution of the benefits and resources arising from the research performed. Please include any details of Prior Informed Consent and Benefit Sharing Agreements obtained. These may be required by field-specific regulations, for example the Convention on Biological Diversity (CBD) and the associated Nagoya Protocol.

Not applicable (this study involved human subjects research only and did not use non-human specimens, archival collections or human remains).

If the material used in your study was imported, please A) provide the year it was imported and B) indicate whether permits were obtained to import/export the materials used, C) provide details of any permits obtained. If this information is not available, please indicate this.

Not applicable (this study involved human subjects research only and did not use non-human specimens, archival collections or human remains).

If you used archival specimens, please state how the material used in your study was acquired by the institute it is held in and provide details of any permits obtained for the original excavations/ sample collection. If this information is not available, please indicate this.

Not applicable (this study involved human subjects research only and did not use non-human specimens, archival collections or human remains).

How was the potential cultural significance of the materials collected in your study to local communities considered in your research design? Were Indigenous peoples and/or local researchers and institutions involved with archaeological excavations / collection of specimens? If so, please provide a description of their involvement.

Not applicable (this study involved human subjects research only and did not use non-human specimens, archival collections or human remains).

If your manuscript includes photographs of human remains please indicate whether authors obtained permission from descendants or affiliated cultural communities to do so.

Not applicable (this study involved human subjects research only and did not use non-human specimens, archival collections or human remains).

## S8 Box A: Impact of the research process on routine care in control clinics during the MAMI Care Pathway trial

### Study buzz and peer support incentivised better care

Shared vision, trial buzz, and supportive supervision for the research activities was motivational and encouraging for routine activities.

### Refreshed and reignited routine IMCI

The trial reminded health workers of how important their job was, which reactivated interest and reignited better IMCI practice.

### Removed common structural constraints to help do routine care better

Some described “not doing anything new but doing what they should do better” because they now could (protected time, dedicated staff, training, supportive supervision, surge support for bottle neck days) but previously weren’t (overstretch, demotivated), that led to improved quality (consistency, thoroughness) during the trial.

### Improved quality and consistency of early growth assessment

Pre-trial training on anthropometric assessment and availability of functional weight scales led to improved quality of measurement and coverage of growth assessment in routine care at 6 weeks vaccination (applied to all infants rather than selection/estimation).

### Increased identification incited impactful action

Screening for trial enrolment identified cases that would not be usually identified in outpatient clinics. This increased clinic attendance. Earlier intervention was associated with better infant outcomes and reduced caseload for malnutrition services at 6 months of age.

*“I have seen a significant improvement in children’s growth and care practices, such as hygiene, as a result, you can even see the change the next time you see them.” Clinic nurse, Control, Deder, 610*

### Improved breastfeeding counselling

For some, there was greater opportunity (identifying problems at baseline study screening that otherwise would be missed) and improved breastfeeding counselling (more attention, more focus, already exists) with witnessed effects on growth.

*“During the MAMI trial, we had at least one opportunity to give breastfeeding counselling during enrolment. In routine care, there is no way these infants get contact with the health workers unless they develop illness and visit the health centre.” Study nurse, Control, Jimma, 522*

*“Unlike before, the control clinic is now doing the routine counselling better than previously. Following the care I have observed improvement in caring practice of mothers and weight gain of the children. Mothers were telling me that we will share their experience to other women. Clinic nurse, Control, Deder, 600*

### Professional ‘contamination’ by study nurses

Some study nurses intervened to support routine care provision in control clinics through supportive supervision and sometimes directly provided routine care.

*“It is unethical and unacceptable for you as a health worker to send mothers with breastfeeding problems home without giving professional guidance.” Study nurse, Control, Jimma 522*

### Reduced illness frequency and severity

Some experienced reduced incidence and severity of illness in the control arm amongst infants followed up with renewed attention after discharge from stabilisation centres.

*“Infants discharged from the stabilisation centre had less frequent illness and illness was less severe for such infants. There are many mothers who told me about this.” Clinic nurse, Control, Deder, 600*

### Raised awareness and expectations

Baseline assessment for maternal and infant problems raised awareness of mothers and health workers of issues they normally do not consider (crying and sleep) of that is missing from routine care (maternal mental health). This may have impacted on expectations of (and possibly satisfaction with) subsequent care/care-seeking.

## S9 Box B: Role of fathers

Emotional, practical and financial support (or lack of) from fathers and family both helped (or hindered) mother’s capacity for infant and self-care. Some mothers described how fundamental his support was for her survival and that of her baby.

For some mothers, involved fathers was helpful (practical and emotional support) for others it was interfering (delaying decision making to enrol in care, blocking follow up visits). For some mothers, a less ‘hands on’ husband was beneficial since she had autonomy to make and act on her decisions. In many families, husbands had the final say.

Some fathers accompanied mothers to the clinic, curious (or suspicious) about what was involved, and in some instances, to safeguard their journey there and back (risky public transport). Some fathers accompanied wives and were keen to understand the details of management that informed support at home.

Fathers saw positive changes in feeding behaviours of their wives (attention, time, interactions) compared to previous children which they attributed to the counselling they had received. Some fathers intensified or adopted new care-related behaviours, such as playing with the baby and took on household chores, liberating maternal time to breastfeed.

Cultural factors influenced if and what direct domestic/childcare support a husband provided, whether he declared it and how he justified it to his outside world of peers (e.g. wife very sick), or confidently didn’t feel he needed to *(“it is nobody’s business but my own”).* Some fathers felt underappreciated:

*“What is considered childcare should not be limited to something like carrying, washing, and playing with the child. I am engaged full time with farming and the intention is to produce adequate food items for the family, this should also be considered as part of care”. Father, Control, Deder, 611*

Realities beneath observations differed. For example, one health worker described how fathers typically chew khat all day, “abandoning” mothers to bear the brunt of household chores and family care. By contrast, a father described immense pressure to meet his household needs, and that chewing khat was the only way they could cope with the heavy physical work upon which the security and welfare of his family depended.

If and how health workers engaged fathers varied. Some health workers escalated father’s involvement when a baby was not responding to treatment or when a mother’s health was a concern. Lack of father’s attendance at clinic appointments was found not a reliable indicator of father’s engagement. Encouraging fathers to attend clinic appointments was useful and appreciated by some fathers but considered unnecessary (he trusted his wife, delegated task sharing, no added value) or impossible for others (minding other children at home, other priority food/income generation work).

*“I have no spare time and no resting time even, so I only want to attend the clinic if my child is ill.” Father, Control, Deder, 611*

Putting pressure on fathers to be ‘seen to do’, such as attend clinic or visibly do domestic chores, could lead some to disengage, compromise his own household commitments, and create family/peer discord.

## S10 Cases A: Insights into maternal mental wellbeing

### Causes and consequences

*“The health of the mother and infant should not be seen as something different. The health condition and growth of the infant depends on the mother’s health. If she has stressful life circumstances, her infant is affected. it is important to identify and manage those conditions.”* ***Mother, Intervention, Jimma, 504***

*“Mothers are highly affected emotionally whenever they have a baby who is malnourished. I am happy whenever I observe a mother smiling, when she sees the change in their infant.”* ***Clinic nurse, Intervention, Jimma, 519***

*“If I feel happy, I can breastfeed well and care for my child.”* ***Mother, Intervention, Jimma, 507***

*“Stressors in mothers greatly impact her breastmilk. I know a mother who had such a problem as she was stressed by the death of her other child. It is very good if health workers can address such things*.*”* ***Father, Control, Deder, 608***

*“Some mothers can be in such financial difficulty that it seriously impacts on their life. Because of this, mothers may be psychologically stressed and not disclose this to anyone. They may curse their life and say, “why did I have this baby?” The health worker cannot solve individual’s private issues like this and will not ask about such conditions.”* ***Mother, Control, Jimma, 505***

*“During pregnancy and after delivery it takes time for mothers to regain their full health. Those times are stressful for the mothers. Furthermore, her physical health condition, social support, socio-economic circumstances, and the care she receives during that period can also determine her wellbeing. Thus, it is beneficial for mothers to explore her mental health. This can prompt a mother to start talking about her experiences, even when she had not originally intended to tell the health professionals and help solve them****.” Mother, Intervention, Jimma, 504***

*“Some babies may be at risk when their mothers experience mental health problems. This relates not only to reduced care, but they may cause harm. Addressing mental health benefits both mothers and children. I know of a mother who became mentally unwell and disengaged from her baby. The grandmother is now raising her baby. These cases are uncommon but do happen.”* ***Health extension worker, Control, Jimma, 513***

*“In recent times, people are more easily irritated and the same applies to women. This influences the care they give the child, including maintaining hygiene and breastfeeding.”* ***Father, Intervention, Jimma, 517***

### Sensitive support

*“We use two questions to screen for maternal mental health. Mothers have no problem responding to the first question. However, when you ask the second question about feelings of low self-esteem and hopelessness, most mothers will not want to disclose a feeling of low-self-esteem to someone else. Of course, there are also mothers who share their innermost feelings without reservation, and we do have client with psychosocial problems*.

*For example, during second follow-up of a baby enrolled in the trial, I approached the mother to ask some personal questions as she reported positive for one of the mental health questions. She feels her husband is too old for her and she is not comfortable with the marital relations she is having with him. She had been uncomfortable telling me this at her first visit.”*

***Clinic nurse, Intervention, Jimma, 500***

*“Maternal mental health support involves good engagement with health workers. The health workers need patience to talk and explore the problem with the mother, as mental health is a sensitive issue. It may need more time for the health workers to identify this condition.”* ***Father, Control, Jimma, 518***

*“I am less comfortable asking about suicidality. I think the same is for mothers, they are comfortable with other questions but not so with this one.”* ***Clinic nurse, Control, Jimma, 515***

*“My colleagues and I are comfortable asking these questions and even go beyond these, such as sexual related conditions in cases having psychosocial problems. People are comfortable this as they understand as it relates to health care.”* ***Clinic nurse, Intervention, Jimma, 500***

*“At the beginning of the trial, I was not comfortable asking questions about suicide as I had no experience of maternal mental health. But with time, this was no longer a problem for me.”* ***Study nurse, Control, Jimma, 522***

### Muscle relaxation technique – a mother’s story

*“I was happy whenever the staff asked me about my own condition. They asked if I was feeling depressed, sad or had lost hope. I understood they asked me this because these conditions relate to my child’s care. Without maternal health, the child may not get adequate breastmilk and his growth is affected. Knowing this helped me to always think about myself*.

*Due to difficulties breastfeeding my infants in the first 2-3 months, my breast became empty, and I had insufficient milk. After I was enrolled into the trial and trained in relaxation, I started to practice it often. Due to this, I have observed great changes in the amount of milk produced and since then, I have only been breastfeeding*.

*After the nurses advised me on how to reduce stress and the effect of stress on my child’s health, I decided to manage my stress and engage in doing relaxation at least twice a day. The relaxation sport [muscle relaxation therapy] has helped me in two ways. One, it increased my milk production and second, it relaxed me and helped to reduce my stress and to feel physically comfortable. Practising it means I am now sleeping well*.

*I didn’t know about this technique and gained knowledge and skills on how to do it. I had never heard that relaxation sport increased breastmilk and now I have practically witnessed it*.

*[Researcher: Did you really experience this because of the technique? Mother: Yes, look, do you not see how one of my breasts is dripping when I am breastfeeding the other breast?]”*

***Mother, Intervention, Jimma, 504***

## S11 Case B: Personal consequences of routine care shortfalls (control clinic) – a family’s story

*“When I reached late pregnancy, I went to hospital for a check-up and found out it was a twin pregnancy. I gave birth at this clinic soon afterwards*.

*I was concerned on how to care for my babies. I did not produce enough breastmilk for twins. My mother then looked after my babies when I was in hospital [due to serious obstetric complications] and gave them infant formula. When I was in hospital, no one asked about my babies. We have limited source of income. These conditions stressed me. Because of my situation, for a while I thought I would die*.

*Once I was discharged, I had several visits to the outpatient clinic before being enrolled into the MAMI trial. The health workers knew me well and that I had twins who were small at birth. This is why they asked me to come to the clinic for trial screening*.

*They found my baby was underweight and told me to stop giving infant formula, but I continued. I was not convinced by them since my breasts were empty and dry and I was afraid about what would happen to my babies if I stopped*.

*Between then and my 6 months visit [RCT endline assessment], I came several times to clinic because my babies were sick. They gave them medication and advised on follow up. They didn’t counsel me on breastfeeding or check my baby’s growth. I am still using infant formula but as they advised me not to use it, I didn’t tell them this. I only tell them about health problems that I think they can solve. We are struggling to pay for the infant formula*.

*Right now, I am glad my babies are not sick, but their growth is not good. Another woman’s baby who was born on the same day is crawling and trying to stand, but my babies are not which makes me unhappy. They are still thin compared to my other children at the same age.”*

***Mother, Control, Deder, 607***

*“The most difficult thing for me is buying formula milk. The price of formula is high and I need to buy for two children. The price of one tin is 800 birr and you need about four per week. Sometimes we overdilute it because of shortage. My income is very low and sometimes I need to borrow money. Asking someone for money is very difficult for me*.”

***Father, Control, Deder, 608***

## S12 Case C: An adolescent mother’s story

*“I am in my twenties. I was educated to grade 4 level; due to lack of my family’s ambition for me, I was not able to go beyond that. That is why I married early*.

*This is my fourth baby. She was full term. Although the health worker did not weigh my baby at birth, she was very small when she was born, compared to my other children; she was so small that I was afraid to carry her. When I came for her first vaccination, the clinic staff told me that her weight was low*.

*I had difficulties through all my pregnancies. I was living dependent on other people. My children had no freedom to play in the compound as the house owner limited what they could do. We have a private room but I have no facilities to fulfil the daily needs of my children. Our family has difficulty getting adequate food*.

*I was very stressed about my personal circumstances, and I had problems sleeping. I was constantly worrying about how long my life was going to continue under such difficult conditions. I now think this is why the weight of my baby was very low at birth.“*

***Mother, Intervention, Jimma, 507***

## S13 Case D: Impact of the research process on routine care in control clinics during the MAMI Care Pathway trial – experiences of a clinic nurse

*“Before the trial, we only assessed children we suspected to have severe wasting by physical observation. Sometimes we just estimated the weight without measuring. Health workers were not as committed as they are now during the trial and mothers were always in a hurry when they came for vaccination. Also, we were not screening children attending vaccination as we assumed they were healthy*.

*But this is no longer the case since the MAMI trial began. We now screen all children under 6 months of age. We have additional human power, and we work together. This has greatly reduced the burden on the health professional and that is why we now screen all infants*.

*Our processes have changed since the trial began. We have started to screen all children under 6 months of age visiting the well-baby clinic and vaccination clinic. Although we screen children attending under-five clinic, they are not eligible for the MAMI trial as they are sick. However, if their weight is found to be low, we will give an appointment to return for screening at the centre. We now also screen the mother, unlike before when we only screened the child*.

*We are now strictly focusing on children in growth monitoring. We are more likely to measure every child visiting the clinic for services since the trial started. Our measurement skills have greatly improved; we did it carelessly before. For example, previously we did not consider removing clothes from the infant during measurement*.

*The way we counsel mothers has greatly improved since the trial began. The attention we are giving to counselling a mother has significantly increased, from how the mother should sit when breastfeeding, to providing a separate room where mothers can breastfeed. It takes you more time to individually counsel and hear the concerns of the mother, however mothers are happy with this approach*.

*Previously, we were enrolling most of these children into the outpatient therapeutic programme (OTP) and now that is not happening – we are counselling mothers rather than referring them. As a result of this, the number of cases attending this clinic has increased.”*

***Clinic nurse, Control, Deder, 610***

## S14 Box C: Researcher positionality, reflexivity and equitable research partnership

### Country leadership and the research agenda

This process evaluation was embedded within a five-year collaborative research partnership between Ethiopian and UK-based institutions. The research agenda was shaped by national evidence needs. Ethiopian policymakers identified implementation evidence as a prerequisite for interpreting the randomised controlled trial (RCT) findings and appraising the potential for integration and scale of the MAMI Care Pathway within the national health system. Formative research, including national consultations and a pre-trial feasibility study, informed the evaluation design and initial programme theory. Ethiopian researchers contributed to study conceptualisation, contextual design, data generation, analysis, interpretation and dissemination.

### Researcher positionality and relationships

The lead researcher (MM) was a UK-based doctoral researcher, paediatric dietitian and international public health nutritionist with clinical, programme implementation, policy and experiential qualitative research experience. The field researcher (SG) was an Ethiopian doctoral researcher at Jimma University, an experienced qualitative researcher and clinical nurse specialising in maternal mental health and child development. Both had undertaken the pre-trial feasibility study as lead and field researcher, respectively. MM completed training in realist methodology and SG in realist interviewing techniques. They exchanged training resources and learning and applied these collaboratively throughout the evaluation.

MM was not culturally embedded in the study settings and conducted much of the evaluation remotely, primarily through email and online meetings, with periodic country visits. Remote working, influenced by the COVID-19 pandemic, meant that MM did not directly collect primary interview data, limiting her interpretive analysis. However, collaborative relationships established with Ethiopian colleagues since 2019 supported open communication, access to contextual knowledge and critical interrogation of emerging interpretations. The contextual expertise of national researchers was integral to realist sense-making, rather than simply supporting data collection and logistical arrangements.

SG’s embedded position within the local research, clinical and health system contexts strengthened the contextual sensitivity of data generation. His professional relationships also facilitated access to the collective expertise of the research team within which this study was embedded and whose members are co-authors of this paper. MB is a practising paediatrician in community health, an academic and the Principal Investigator (PI) for the RCT. MA is a psychologist, academic and co-PI for the trial. Both the study and MM’s own learning and development benefited from their complementary expertise and inter-professional relationships throughout the research process.

SG’s concurrent role as an RCT study nurse and involvement in specialist implementation support in Jimma carried the potential to influence both data generation and interpretation. His relationships with health workers differed between the two study sites, potentially influencing the openness of participants’ responses, including through familiarity or concerns about perceived professional appraisal. He had no prior relationships with the mothers and fathers interviewed, which may have facilitated candid accounts but also could have limited disclosure of sensitive experiences.

These considerations were addressed through ongoing reflexive dialogue, critical reflection on interviewing techniques, active pursuit of diverse perspectives, time spent establishing rapport with participants, and assurances of confidentiality and anonymity. Participants were reassured that the evaluation concerned the intervention and its implementation rather than individual performance.

### Power dynamics and equitable knowledge co-production

MM’s longstanding involvement in the international nutrition sector, senior position at a UK-based organisation and role as co-creator of the MAMI Care Pathway influenced the research questions asked and carried the potential for positive bias. MM and MK had co-conceptualised and overseen global development of the MAMI Care Pathway and contributed to WHO malnutrition guideline development. Most co-authors were also researchers involved in the RCT. These overlapping roles brought considerable technical and contextual knowledge but required explicit reflexive attention to how professional interests, institutional affiliations, relationships and prior assumptions might influence problem identification and interpretation.

MM recognised that her professional standing risked positioning her as a default expert, potentially constraining equitable knowledge co-production. Undertaking doctoral research on the MAMI Care Pathway while holding a senior position within a UK-based international organisation also risked reinforcing perceptions that expertise and leadership reside at the global rather than national level. To counter these dynamics, MM deliberately adopted a learner stance during her doctoral research, a position shared with SG and several Ethiopian colleagues undertaking doctoral studies within the wider research project. Close collaboration, mutual learning and established relationships supported critical dialogue and enabled national colleagues to challenge her interpretations and hold her to account.

The research partnership sought to mitigate power asymmetries through collaborative study design and analysis, investment in existing national research capacity, shared learning opportunities and recognition of national expertise and leadership. However, these efforts did not eliminate structural inequities, including differential access to professional development, research funding, information and international policy fora. Where possible, MM facilitated access to training, information and professional networks, recognising that such actions could not overcome the systemic barriers sustaining these inequities.

MM’s position as a visiting international researcher also carried the potential to evoke feelings of judgement among health workers and mothers. Efforts were made to reduce social distance and engage respectfully with health workers and caregivers during country visits. While these interactions appeared to support relational trust, positional boundaries persisted and may have influenced interactions and knowledge generation.

### Reflexivity in realist theory generation and interpretation

The realist-informed approach provided a means to accommodate diverse perspectives and experiences without seeking artificial consensus. Researcher subjectivity was recognised as a potential resource for theory generation, while requiring systematic examination to distinguish plausible explanatory theories from assumptions.

MM’s professional experience and longstanding involvement in the development of the MAMI Care Pathway sensitised her to specific implementation issues and influenced judgements of analytical relevance. While this brought depth and nuance to theory generation, it also carried the risk of privileging particular interpretations. Recognising her lack of lived experience in Ethiopia reinforced the importance of systematically consulting national colleagues and testing emerging interpretations against contextual knowledge and empirical evidence.

Reflexivity was embedded within the research process. Before primary data collection, MM interviewed SG to pilot interview questions, demonstrate interviewing techniques and elicit baseline perspectives informed by his embedded position. This provided an opportunity to examine how their respective roles, experiences and assumptions might influence data generation and analysis. Reflexive dialogue continued throughout fieldwork and analysis.

The evaluation’s embeddedness within the wider research project facilitated timely triangulation of emerging findings and interrogation of interpretations against operational realities. However, attention was also given to how the differing professional and institutional positions of national researchers might influence the implementation challenges they identified and the responses they developed. For example, the research lead in Jimma was a practising paediatrician working within clinics, whereas the research lead in Deder occupied a project management role within an NGO supporting clinic delivery.

Context – mechanism - outcome configurations provided a systematic means to document, interrogate and refine explanatory theories. Both positive and counter-programme theories were developed, with active pursuit of confirmatory and contradictory evidence. This helped make analytical reasoning transparent, exposed interpretations to challenge and sensitised researchers to unintended consequences, uncertainties and alternative explanations. The contribution of national researchers was particularly important in uncovering contextual meaning and challenging interpretations generated by the lead researcher.

### Global–national power dynamics, mutual learning and knowledge brokerage

MM’s dual positioning within international policy processes and country-level research enabled knowledge brokerage between these contexts. This also exposed inequities in access to information, recognition of expertise and influence over policy development.

For example, during national consultations, MM shared with Ethiopian stakeholders the reasoning underlying recommendations in WHO malnutrition guidelines that was not explicit in published guidance. She communicated national concerns regarding interpretation of recommendations to international guideline developers and facilitated exchanges between international researchers and national guideline developers to enable timely access to emerging research evidence. These actions supported more contextualised interpretation of global guidance and sought to address inequities in access to knowledge that could influence national policy decisions.

Engagement in Ethiopia’s national malnutrition guideline update also exposed instances of deference to international actors over national experts, alongside constraints imposed by donor-driven timelines and siloed institutional mandates. These experiences highlighted how international development and technical support structures can inadvertently undermine national leadership, even where their stated intent is to support it.

MM sought to mitigate these dynamics by facilitating national and subnational representation in guideline development and international policy fora and amplifying the leadership and expertise of Ethiopian colleagues in national and international meetings. However, she recognised her own position within these systems and how her presence and professional standing could inadvertently reinforce the power asymmetries she sought to address.

Developing a realist lens increased MM’s awareness of the social mechanisms shaping global policy processes, including systems in which she had long participated. This reinforced the importance of transparent documentation of the reasoning underlying policy decisions, critical examination of the assumptions informing international guidance, and recognition of national and subnational expertise in knowledge generation.

Mutual learning was considered important to equitable research and policy engagement, including recognition of opportunities for higher-income settings and international institutions to learn from Ethiopian evidence and experience.

National researchers co-led the interpretation and dissemination of findings, including consultations with policymakers and health workers to examine implications for routine health services.

Community-level dissemination was led by national researchers. These processes were intended to strengthen national ownership and support the application of findings within the Ethiopian health system.

Researcher responsibility extends beyond the period of data collection. Data were entrusted to us with the expectation of making a difference to the care of at-risk infants and their mothers in Ethiopia and worldwide. MM drew on learning from this study in a subsequent policy advisory role to inform EU negotiations on international development assistance mechanisms and budgets. This included brokering and accompanying an Irish political delegation to Ethiopia to examine how EU policy and financing instruments respond to the needs of at-risk infants and their mothers, and to foster co-leadership and coalition around systems investments aligned with national priorities. This experience extended MM’s responsibility for knowledge brokerage beyond the research setting, creating opportunities to bring locally generated knowledge and lived realities into international policy processes, while remaining mindful of power dynamics and the primacy of national priorities.

Throughout the evaluation, MM regarded reflexivity as integral to methodological rigour, equitable research practice and ethical responsibility. The intention was not to eliminate researcher subjectivity, but to make its influence on knowledge generation visible and open to scrutiny. This required analytical humility, acknowledgement of uncertainty and persistent power asymmetries, and a willingness to reconsider interpretations in light of empirical evidence and the experiences and expertise of others.

*This reflection was prepared by MM (first author) and reviewed by co-authors, who were invited to consider, for example, the accuracy of the representation of their roles and contributions, their perspectives on how researcher relationships and power dynamics influenced the research process, and any alternative interpretations or experiences they wished to share. Their input is reflected in the final statement*.

